# Experimentally Testing New Measures of Preference-Behavior Alignment in Family Planning: A Mixed-Methods Study

**DOI:** 10.64898/2026.12.14.26369889

**Authors:** Mahesh Karra, Ben Bellows, Pavani Chopra, Livia Montana, Ilene Speizer, Beth Sully, Kelsey Holt, Jewel Gausman, Claire Rothschild, Kerry MacQuarrie, Kristen Burke, Carolina Cardona, Celia Karp, S Anukriti, Catalina Herrera Almanza, Sarah Vincent

## Abstract

Existing indicators of family planning demand and unmet need are defined in terms of a woman’s fertility preferences and her current behavior, capturing neither contraceptive preferences nor method preference-behavior alignment. In a mixed methods study, we fielded a randomized survey experiment with 1,350 women of reproductive age in India and Kenya, most of whom were current contraceptive users, to evaluate proposed indicators of alignment. Our main analysis compares four indicators that classify women by their current method preference: preference-aligned fertility management (PFM), preference-use concordance (PUC), and conditional and unconditional contraceptive concordance (CCC and CCU). Unmet need was measured across all arms, and cognitive interviews were conducted to validate question phrasing and respondent comprehension. Adjusting for country, survey language, age, education, marital status, and parity, the predicted share of women classified as aligned was 54.3 percent for PFM, 75.4 percent for PUC, 35.5 percent for CCC, and 72.7 percent for CCU, differing significantly across most pairwise comparisons even after correcting for multiple hypothesis testing. This range is consistent with two sources of variation: a construct difference, with PFM and PUC defining alignment at the method-specific level (treating a user who does not want to be using her current method as discordant) and CCC and CCU at the use level (treating that same user as aligned, since she is in fact using a method); and an elicitation-strategy difference, where hypothetical questions (“If you could switch, would you”) elicit more reported switching than direct questions (“Do you want this method?”). When CCC and CCU were reconstructed to treat a user who does not want to be using her current method as discordant, matching the definition already used by PFM and PUC, the two reconstructed hypothetical measures (modified CCC and modified CCU) cluster at around 20 percent, while the two direct measures (PFM and PUC) ranged from 54 to 75 percent. Holding the construct fixed, the hypothetical indicators, as fielded, classified substantially more women as misaligned than direct indicators.

## 1 Introduction

Reproductive agency is a cornerstone of women’s health, embodying the principle that individuals have the right to make decisions over their own reproductive health care that reflect their preferences (Bhan et al., 2022; Upadhyay et al., 2014; Purdy, 2006; UNFPA, 2014; Hardee et al., 2014b). A high-quality family planning and reproductive health (FP/RH) program is therefore not only determined by the achievement of good reproductive health outcomes but also prioritizes helping individuals, as the primary decision-makers, to maximize a complex and evolving set of preferences around their future fertility, health, and well-being (Karra, 2022; Diamond-Smith et al., 2018; Dehlendorf et al., 2016). For this reason, an individual’s demand for contraception and FP services differs from most other interventions in health; while one can presume that individuals consistently have a demand for health interventions that reduce their risk of morbidity and mortality, the same cannot be said for the demand for contraception since women and couples may seek to become pregnant over their lifetimes (Cleland et al., 2014; Casterline and Sinding, 2000). As a result, it has become incumbent on FP/RH programs to: 1) demonstrate that a demand for FP/RH exists; and 2) measure the extent to which this demand is met (Westoff and Pebley, 1981; Westoff, 1988; Bradley and Casterline, 2014; Bradley et al., 2012). Historically, the indicators used to track this demand, contraceptive prevalence and unmet need foremost among them, have taken contraceptive *use* as the organizing outcome, treating uptake as the implicit measure of success and leaving women’s own preferences and reproductive desires largely outside the metric (Senderowicz, 2020; Holt et al., 2023; Canning and Karra, 2023; Burke and Potter, 2023). It is this orientation, rather than the importance of measuring demand itself, that motivates the reorientation toward person-centered, preference-based indicators that we adopt below.

There has been a growing call from researchers, policymakers, and practitioners to develop new indicators that effectively promote women’s reproductive health and agency (Bingenheimer et al., 2023; Speizer et al., 2025a; Hardee and Jordan, 2021). By reorienting measurement around person-centered, preference-based indicators, FP providers and programs can better identify gaps in access and care that are articulated by women themselves (Senderowicz, 2020; Holt et al., 2017, 2024); responding to these gaps, in turn, would positively contribute to women’s agency, health, and well-being (Speizer et al., 2025b). To date, public health systems rely on indicators such as contraceptive use and unmet need to guide funding allocations, program design, and accountability (United Nations, 2015; Choi et al., 2015; World Health Organization, 2023). These indicators shape programmatic decisions affecting all populations, including how need is defined, which populations are prioritized, and how success is evaluated; however, they have been critiqued for assuming a demand for contraception among women who are not using contraception but who report a desire to delay or avoid pregnancy (Karra, 2022; Cleland et al., 2014; Senderowicz et al., 2023; Sedgh and Hussain, 2014). As a result, these indicators risk misclassifying women’s preferences and incentivizing uptake-oriented policies that do not reflect women’s reproductive goals, especially in contexts where contraceptive decision-making is shaped by complex social, relational, and structural factors (Senderowicz, 2019; Hardee et al., 2014a; Silverman et al., 2020; Burke et al., 2020; Kavanaugh et al., 2022).

To address these gaps, efforts have been made to introduce new, person-centered indicators that capture the alignment between preferences and behavior in FP decision-making to both estimate and meet the demand for FP/RH services. While calls for new measures have been enthusiastic, the development and implementation of new indicators have been conspicuously slow. Recent advances, which were highlighted in the 2023 and 2025 special issues in *Studies in Family Planning* and at conference sessions at the 2023 to 2025 Population Association of America (PAA) annual meetings, have focused on conceptualizing new approaches to person-centered, rights- and justice-based measurement in FP/RH (Bingenheimer et al., 2023; Speizer et al., 2025a). This work has proposed revisions to unmet need itself, by measuring it as a point prevalence (Moreau et al., 2019), estimating it counterfactually from women in “ideal” family planning environments (Karra, 2022), or counting users who are dissatisfied with their method as having an unmet need (Rominski and Stephenson, 2019; Rothschild et al., 2021); it has re-examined intention to use as a measure of demand (Boydell and Galavotti, 2022); and a growing literature compares women’s preferred and current methods (He et al., 2017; Judge-Golden et al., 2020; Huber-Krum et al., 2021; Burke and Potter, 2023; Gómez et al., 2024; Arteaga et al., 2026), finding that unfulfilled method preferences are associated with discontinuation (Burke and Potter, 2023; Cardona et al., 2024a) and that method preferences themselves change over time (Cardona et al., 2024b).

Several new indicators have also been proposed in response to these calls (Senderowicz, 2020; Holt et al., 2023; Vincent et al., 2025; Bullington et al., 2025; Frost et al., 2026; Person-Centered Reproductive Health Program, 2026); however, their implementation and validation have been limited to a few settings (e.g., Rothschild et al., 2024), and they have not been systematically compared to one another or to existing standards. As a result, policymakers lack causal evidence on how different indicator choices shape estimates of demand, subgroup disparities, and program performance. This mixed-methods study addresses that exact gap by treating measurement itself as the object of evaluation to generate evidence on how alternative indicators influence inference and decision-making in FP policy and programs.

The objective of this study is to generate causal evidence on how the choice among recently developed, person-centered FP indicators shapes measured preference-behavior alignment, and to examine the measurement properties that drive those differences, by means of: 1) a randomized survey experiment with women aged 18-49 in India and Kenya; and 2) cognitive interviews with women, conducted before the experiment and used to refine the survey instrument, to understand how indicators were interpreted and whether survey questions were effectively phrased and posed to elicit the intended information (Drennan, 2003). Nivi’s WhatsApp-based digital infrastructure provides the platform for recruiting and efficiently implementing the survey experiment with respondents in both settings. As part of the experiment, alternative measures of preference-behavior alignment are experimentally tested against commonly used indicators such as unmet need and intention to use contraception (Bradley et al., 2012; Boydell and Galavotti, 2022). By randomizing respondents to different indicator variants, the study estimates how measurement choice affects prevalence estimates, subgroup classification, and agreement across measures. The broader purpose of this study is to contribute to an emerging international agenda aimed at centering women’s experiences, choices, and preferences within FP measurement systems. By refining these indicators, the project aims to improve the conceptual and empirical tools that can inform program design, policy-making, and global monitoring efforts.

## 2 Data and Experimental Design

### 2.1 Study Setting

The data come from a randomized survey experiment conducted among women of reproductive age in India and Kenya. Respondents were recruited and surveyed through Nivi, a digital, WhatsApp-based, self-care platform that delivers reproductive health information and services to women in both countries (Nivi, Inc., 2026). The platform setting allows the measurement experiment to be embedded directly within an existing survey workflow, so that randomization to an indicator condition occurs unobtrusively and respondents are able to complete the assigned module as part of a single, self-administered interview. Conducting the experiment in two distinct contexts allows us to assess whether differences across indicators are a stable feature of the measurement instruments themselves or are sensitive to the contraceptive method mix, fertility norms, and FP program environment of a particular setting.

India and Kenya are particularly suitable for evaluating these new measures. Both countries have diverse reproductive health landscapes, high levels of engagement with digital health platforms, and a growing reliance on self-care and self-guided decision-making tools. In India, modern contraceptive prevalence among currently married women of reproductive age is approximately 56 percent (about 67 percent for any method), and the method mix is dominated by female sterilization (roughly 38 percent of married women), with reversible and shorter-acting methods used far less and prevalence varying substantially by geography, age, and urban-rural residence (Government of India, 2022). In Kenya, modern contraceptive prevalence among currently married women is comparable or somewhat higher, at roughly 57 percent, but the method mix is far more diverse and is concentrated among injectables and implants, with long-acting, reversible methods growing alongside traditional and short-acting options (Kenya National Bureau of Statistics and ICF International, 2023). These distinct contexts provide an opportunity to test how well the new indicators perform across varying reproductive health environments.

Nivi’s WhatsApp-based digital platform provides a unique infrastructure for reaching women confidentially and efficiently. This study leverages Nivi’s infrastructure to implement a randomized survey experiment and to recruit women for cognitive interviews that probe how they interpret key measurement items. The rationale behind using a mixed-methods approach is to complement robust quantitative testing with qualitative inquiry to understand how women make sense of complex constructs and to determine whether survey questions are appropriately phrased to elicit the intended information.

### 2.2 Sample

Eligible respondents were women aged 18 to 49 who were not currently pregnant at the time of the survey. After screening, eligible women who consented were randomized to one of five measurement arms (four in the main analysis; the fifth, ITU, is reported in Appendix B) and completed the corresponding module. All respondents, regardless of assigned arm, answered a common block of screening and background questions that included age,^1^ education, marital status, parity, fertility preferences and current contraceptive use. This common block provides the source of the covariates that are used for adjustment and of the fertility preference inputs to the traditional comparison measures of unmet need and unwanted FP use that are described in subsection 2.5; the current use input to those measures comes from the use question in each arm’s module. As the common-block items precede and are independent of the randomized module, they are measured identically across all arms.

Before the measurement module, all eligible women were also asked about current contraceptive use (“Are you currently doing something or using any method to delay or avoid getting pregnant?”). Both users and non-users were eligible for the study. Sampling into the experiment was stratified by this screening response, and current users were deliberately oversampled whereby all women who reported current or occasional use were randomized, while a random half of the women who reported non-use or did not know were randomized and the remainder were routed out of the survey before arm assignment. Of the 1,890 eligible women who answered the question, all 1,262 users and 305 of 628 non-users (48.6 percent) were randomized. We oversampled users because the indicators differ most in how they classify current users, in particular users who do not want their current method, and a user-heavy sample increases the number of such women observed in each arm. Current users therefore make up about 82 percent of the analytic sample, and non-users are under-represented by design relative to the eligible population. The corresponding cost is less precision on the non-use margin: comparisons of how the indicators classify women who are not using a method but want to are less well powered than comparisons among users. Because the sampling fraction depends only on a pre-randomization characteristic and is the same for every arm, the oversampling does not affect the internal validity of the cross-arm comparisons, but the pooled prevalences describe a user-heavy sample rather than the eligible population. Use recorded at screening precedes randomization; we report it as a balance characteristic (Table A1, Table A2); the share of each group that was randomized is reported in Table A28, and allocation across arms within each group in Table A29.

### 2.3 Experimental Design and Randomization

Figure A1 presents the experimental design. The experiment manipulates a single factor: the measurement instrument used to assess preference-behavior alignment. Each respondent was randomly assigned to one of five arms. Four operationalize competing indicators of current preference-behavior alignment and constitute the main analysis: 1) preference-aligned fertility management (PFM), as defined by Holt et al. (2023); 2) preference-use concordance (PUC), as proposed by Speizer et al. (2026); 3) conditional contraceptive concordance, as originally defined by Vincent et al. (2025) (CCC); and 4) unconditional contraceptive concordance (CCU), a modified version of CCC. The fifth arm fielded a modified measure of intention to use contraception (ITU).^2^ Because ITU is anchored on *future* intention rather than current method preference, we treat it as a conceptually distinct construct and report it separately in Appendix B. Randomization was embedded in the survey workflow at the screening question on current use (Section 2.2); the realized allocation is reported in Table A29. Because the only element that varies across arms is the set of questions used to classify a woman as aligned or misaligned, including the current use question asked within each module, the design isolates the causal effect of each indicator, as fielded, on measured alignment. The target allocation was 3:3:3:3:2 across the PFM, PUC, CCC, CCU, and ITU arms. Realized allocation departed modestly from this target within both baseline use strata (Table A29), with PFM over-represented among baseline users and ITU over-represented among baseline non-users; all models adjust for the pre-randomization covariates that are listed in subsection 2.5.

The four indicators differ along two conceptual dimensions that organize the analysis. The first is the *construct* each indicator measures. PFM and PUC operationalize alignment at the *method-specific* level: a current user who does not want to be using her current method is classified as *misaligned*, because her behavior does not match her stated preference about that method. CCC and CCU instead operationalize alignment at the contraceptive use level, where the same woman who is using a method but does not want her current method is classified as aligned because she wants to be using a method and is, in fact, using one.^3^ The second dimension is the *elicitation strategy*. PFM and PUC use *direct* elicitation, asking the respondent whether her current behavior is what she wants (“Do you want to be using this method?”). CCC and CCU use *hypothetical* or counterfactual elicitation, inviting the respondent to consider deviating from her current behavior (“If you could switch, would you?”). These two dimensions, construct and elicitation strategy, are the lens through which the indicators are compared throughout the study.

Figure 1 maps the indicators onto these two dimensions, with example wording and the adjusted share of women classified as aligned under each indicator. The figure also highlights the two re-constructed (“modified”) versions of CCC and CCU, defined in section 2.5: holding the elicitation strategy fixed, but treating a user who does not want to be using her current method as discordant, moves CCC and CCU from the use-level row into the method-specific row, where they converge with one another (and, as a supplementary result, with ITU). We note that the figure is a conceptual map rather than a factorial design, as no indicator that we test pairs a use-level construct with direct elicitation, and the arms also differ in the wording, response options, and position of the current use question (Table A1).

**Figure 1:**
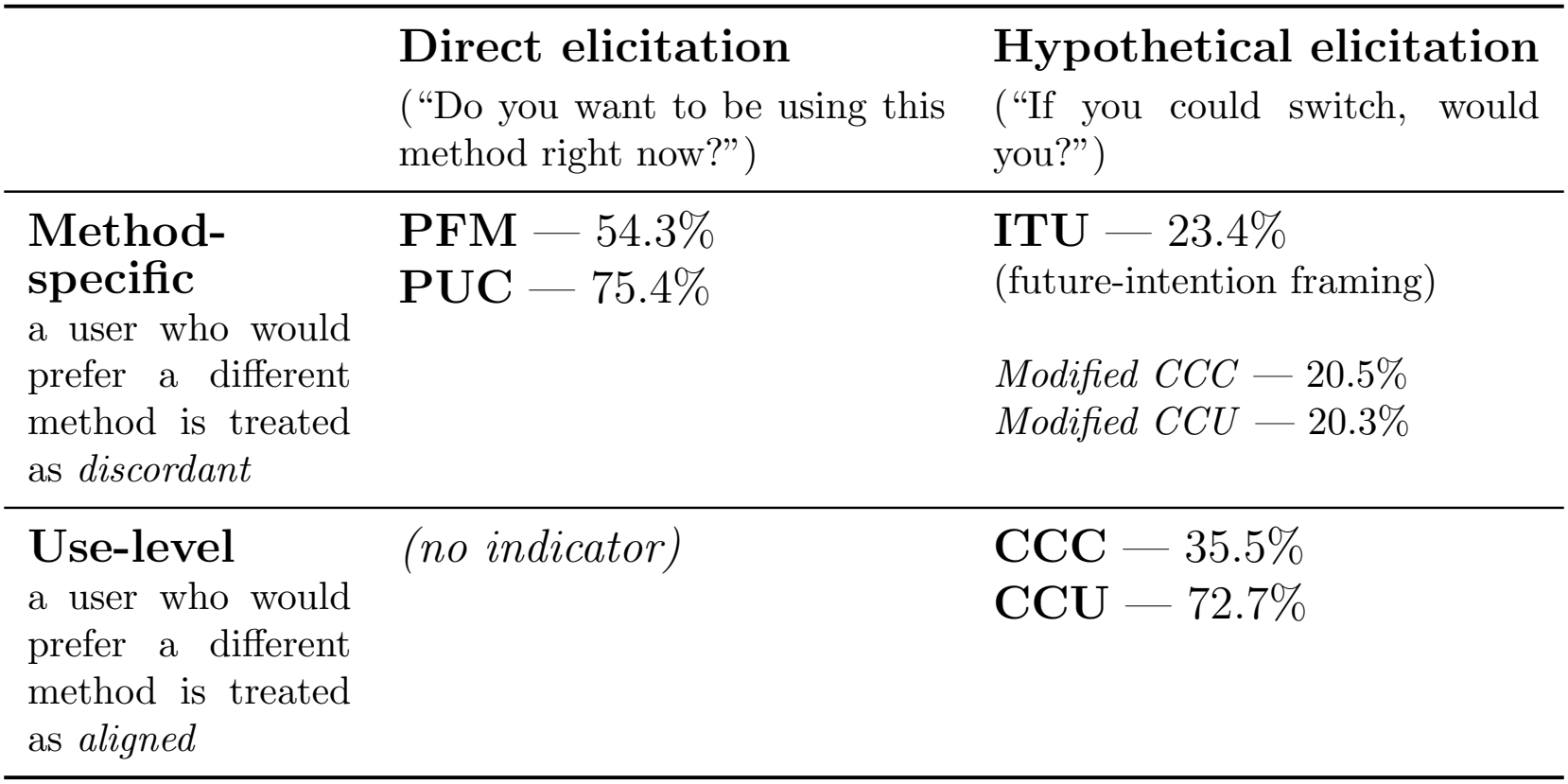
Alignment indicators by construct and elicitation strategy. *Note*: Each cell reports the indicator’s adjusted predicted alignment based on the full sample from India and Kenya (Table A8; modified CCC and CCU from Table A13). PFM and PUC ask respondents directly whether their current method is what they want; CCC, CCU, and ITU invite respondents to consider switching to, stopping, or starting a method. Re-constructing CCC and CCU under the method-specific definition (*modified* ) moves them into the upper-right cell, where all three hypothetical elicitation indicators converge at around 20%. The empty lower-left cell reflects that no indicator we test pairs a use-level construct with direct elicitation. Cells report the adjusted share of women classified as aligned (predicted probabilities from Table A8 and Table A13; ITU from Appendix B). Modified CCC and CCU re-classify a user who does not want to be using her current method as discordant, matching the PFM/PUC method-specific definition, which moves them into the method-specific row.

### 2.4 Measurement of Preference-Behavior Alignment Indicators

Table 1 maps each indicator to the survey items that determine it; the full instrument appears in Appendix C.

**Table 1:** Survey items used to construct each alignment indicator.

| **Indicator** | **Item** | **Question wording** | **Role in the indicator** |
|---|---|---|---|
| **PFM** *method-specific construct, direct elicitation* (Arm A) |  |  |  |
|  | A301 | “Do you currently want to be using any method to avoid pregnancy…?” | Use-level preference (Step 1) |
|  | A302 | “Are you currently using any method to avoid pregnancy?” (Yes/No/Sometimes) | Behavioral anchor (current use) |
|  | A304 | “Do you want to be using [METHOD] right now?” (current users only) | Method-specific test (Step 2) |
| **PUC** *method-specific construct, direct elicitation* (Arm B) |  |  |  |
|  | B301 | “Are you currently using any method to avoid pregnancy…?” (Yes/No/Sometimes) | Behavioral anchor (current use) |
|  | B303 | “…Is that what you want — to be doing or using something to prevent pregnancy right now?” (users) | Use-level preference, users |
|  | B305 | “…Is that what you want — to *not* be using anything…right now?” (non-users; “no” = wants a method) | Use-level preference, non-users |
|  | B304 | “Do you want to be using [METHOD] to prevent a pregnancy right now?” (users) | Method-specific test (Step 2) |
| **CCC** *use-level construct, hypothetical elicitation, conditional skip* (Arm C) |  |  |  |
|  | C301 | “Are you currently doing something or using any method to delay or avoid getting pregnant?” | Behavioral anchor (current use) |
|  | C303 | “If you could stop using your method, would you choose to stop?” (users) | Wants FP (stop margin); **“yes” skips C304** |
|  | C304 | “If you could switch to another method, would you choose to switch?” (asked *only* if C303 = no) | Switch margin — unobserved for would-stop group |
|  | C306 | “If you could use a method, would you choose to use a method?” (non-users) | Wants FP, non-users |
| **CCU** *use-level construct, hypothetical elicitation, unconditioned* (Arm D) |  |  |  |
|  | D301 | “Are you currently doing something or using any method to delay or avoid getting pregnant?” | Behavioral anchor (current use) |
|  | D303 | “If you could stop using your method, would you choose to stop?” (users) | Wants FP (stop margin) |
|  | D304 | “If you could switch to another method, would you choose to switch?” (asked of *all* users) | Switch margin — fully observed |
|  | D306 | “If you could use a method, would you choose to use a method?” (non-users) | Wants FP, non-users |
| **ITU** *future-intention construct* (Arm E; Appendix B) |  |  |  |
|  | E301 | “Are you currently doing something or using any method to delay or avoid getting pregnant?” | Behavioral anchor (current use) |
|  | E303 | “How likely is it that you will continue to use this method in the next 12 months?” (users) | Continuation intent |
|  | E304 | “How likely is it that you will discontinue family planning completely in the next 12 months?” (users) | Discontinuation intent |
|  | E305 | “How likely is it that you will switch to a different FP method?” (users) | Switch intent |
|  | E307 | “Do you intend or plan to use a method…at any point in the future?” (non-users) | Future-use intent |

*Note:* Each indicator is built from a behavioral anchor (current use) plus one or more preference items. PFM and PUC elicit the method preference *directly* (“do you want this method?”); CCC, CCU, and ITU elicit it *counterfactually* or prospectively (“if you could switch…” / “how likely…”). CCC’s conditional skip (C303 = yes → end) leaves the switch preference of would-stop users unobserved; CCU removes that skip. Response options are Yes/No (with “Don’t know”/“Refused” treated as missing) except the ITU items (four-point likelihood scale) and A302/B301 (which add “Sometimes”). The full instrument is presented in Appendix C.

Each arm classifies a woman as aligned (= 1) or misaligned (= 0) using a short sequence of questions specific to that arm. In most arms, current contraceptive use is established first and serves as the behavioral anchor against which stated preferences are compared; PFM is the exception, posing its use-level preference item before the current use item, a question order feature that we return to in section 5. We describe the construction and coding of each indicator in turn. ‘Don’t know’ and ‘refused’ responses on the preference-determining questions and the current use question are treated as missing and excluded from the corresponding indicator.

#### 2.4.1 Arm 1: Preference-Aligned Fertility Management (PFM)

PFM is a direct elicitation, method-specific indicator constructed in two steps. In following Holt et al. (2023), *Step 1* assesses use-level alignment by comparing a woman’s stated preference for using a method - whether she wants to be using a method to avoid pregnancy^4^ with whether she is currently using one (current users include those who report using “sometimes”). A woman is use-level aligned if her preference for use equals her behavior (a user who wants to use, or a non-user who does not want to use). *Step 2* adds a method-specific test that is applied to current users only: the user is asked whether she wants to be using *this* method right now.^5^ A user who answers “no” (i.e., does not want to be using her current method) is reclassified as misaligned even though her use-level preference matched her behavior. Non-users carry forward their Step 1 classification, since the method-specific question does not apply to them. A woman is coded PFM-aligned (= 1) only if she is aligned at both steps.

#### 2.4.2 Arm 2: Preference-Use Concordance (PUC)

PUC is also a direct elicitation, method-specific indicator, constructed analogously to PFM but eliciting the use-level preference separately for users and non-users. As proposed by Speizer et al. (2026), current use is established first. Among users, the use-level preference is taken from whether the woman reports that her current use is what she wants;^6^ among non-users, it is taken from whether she reports that not using is *not* what she wants (i.e., a non-user who says her non-use is not what she wants is coded as wanting a method).^7^ As in PFM, Step 1 codes a woman as use-level aligned when this preference matches her behavior, and Step 2 applies a method-specific test to current users (whether she wants to be using her current method now).^8^ A woman is coded PUC-aligned (= 1) only if she is aligned at both steps; non-users carry forward their Step 1 classification.

#### 2.4.3 Arm 3: Conditional Contraceptive Concordance (CCC)

CCC is a hypothetical elicitation indicator operationalized at the contraceptive use level (Vincent et al., 2025). Current use is established first. A woman is classified as *wanting FP* if: i) she is a non-user who reports she would use a method;^9^ or ii) she is a user who reports she would *not* stop using a method;^10^ Users who report they would stop are routed past the switch question by the conditional skip and are classified as not wanting FP, regardless of whether they would in fact switch to a different method. The stop-and-switch group is therefore not observable under CCC, which is a structural limitation of the conditional design that the Arm 4 (CCU) instrument is built to correct.

A woman is coded CCC-aligned (= 1) when her preference for FP equals her current use (a user who wants to be using a method, or a non-user who does not). Because alignment is defined at the use level, a user who would prefer to switch to a different method is still counted as aligned. The defining feature of CCC is its *conditional skip pattern*: the switch question is asked conditionally, so that users who report they would stop their method are routed away from the subsequent switch question. As a result, the switcher population is only partially observed under CCC, a limitation that the Arm 4 design is constructed to correct.

#### 2.4.4 Arm 4: Unconditional Contraceptive Concordance (CCU)

CCU is identical in construct to CCC, a hypothetical elicitation, use-level indicator, but removes the conditional skip pattern. The switch question is asked of *all* current users rather than only of those who would not stop, so that the full population of women who would prefer to switch methods is observed. A woman is classified as wanting family planning if she is a non-user who would use a method, a user who would not stop, or a user who would switch; she is coded CCU-aligned (= 1) when her preference for family planning equals her current use. As with CCC, a switcher is counted as aligned under the use-level definition, and this includes users who report that they would both stop their method and switch to another; we treat them as wanting to use a method, although that pair of answers could also reflect acquiescent responding. The contrast between CCC and CCU therefore isolates the effect of the conditional skip pattern, holding the construct and the elicitation strategy fixed.

### 2.5 Key Outcomes and Coding

The analysis uses one primary outcome, a binary indicator of preference-behavior alignment, together with a set of comparison measures and a categorical decomposition that allow us to interpret *why* the indicators diverge.

#### 2.5.1 Primary outcome: binary alignment

The primary outcome, *align*, is the respondent’s classification under her assigned arm’s indicator, coded 1 for aligned and 0 for misaligned, as defined in Section 2.4. Operationally, *align* takes the value of PFM in Arm 1, PUC in Arm 2, CCC in Arm 3, and CCU in Arm 4. Differences in the adjusted prevalence of *align* across arms are the central object of the analysis, since under randomization any systematic difference is attributable to the indicator rather than to the women being measured.

#### 2.5.2 Current contraceptive use

Current use is the common behavioral anchor underlying every indicator and is also reported on its own. It is coded 1 for any woman who reports currently using (or sometimes using) a method (modern or traditional), drawn from the use question in her assigned arm, and 0 otherwise. The use question is similar across arms but differs in wording, response options, and position (Table A1), and reported use differs by arm among women who gave the same answer at screening (Table A30), so current use is itself partly an outcome of the assigned module.^11^

#### 2.5.3 Traditional comparison measures: unmet need and unwanted use

To benchmark the new indicators against established measures, we construct two traditional measures from the fertility preference items in the common block and the current use question in each respondent’s assigned arm, so that they are available for *all* respondents regardless of assigned arm. *Unmet need* is coded 1 for a woman who wants to space or limit childbearing - that is, who wants no (more) children or wants to wait two or more years for her next birth - but is not currently using a method, and 0 otherwise. *Unwanted use* (sometimes “unwanted family planning use”) is coded 1 for a woman who wants a child within two years yet is currently using a method, and 0 otherwise (Canning and Karra, 2023). These follow the conventional logic that ties contraceptive demand to fertility preferences, in contrast to the preference-based logic of the new indicators.^12^

#### 2.5.4 Control concordance and demand satisfied

From the two traditional measures, we derive two reference concordance measures. *Control concordance* is the complement of any traditional discordance: a woman is discordant if she has either unmet need or unwanted use, and concordant (= 1) otherwise. *Demand satisfied* is defined more narrowly as the complement of unmet need (1 *− unmet need*). Both serve as external benchmarks against which each new indicator’s agreement is assessed (via Cohen’s *κ* and McNemar’s test) in the Results, Section 4.

#### 2.5.5 Method-specific (modified) concordance

To compare the indicators on a common conceptual footing, we re-construct CCC and CCU under the method-specific definition used by PFM and PUC, in which a switcher is treated as *misaligned*. In the modified measures (*ccc_mod*, *ccu_mod*), a current user is coded aligned (= 1) only if she would *neither* stop *nor* switch her method; a user who would stop, or who would switch, is coded misaligned; non-users are coded as in the original (aligned if they do not want a method). The modified measures are combined with the unchanged PFM and PUC into a four-arm method-specific alignment variable used in the corresponding tables.

#### 2.5.6 Decomposition into alignment categories

Finally, to show that indicators producing similar binary alignment rates may classify *different* women as misaligned, we decompose the binary outcome into five mutually exclusive categories defined by the cross-classification of preference and current use, with a separate switcher subcategory among current users:

1. **Aligned — wanted user**: currently using, wants a method, and satisfied with the current method (not a switcher);
2. **Aligned — wanted non-user**: not using and does not want a method;
3. **Misaligned non-use — unwanted non-use**: not using but wants a method;
4. **Misaligned use — unwanted use**: using but does not want any method;
5. **Misaligned — wants to switch**: using and wants a method, but does not want her current one.

Each indicator assigns respondents to these categories using its own preference and switching questions, so the category distributions differ across arms both because the arms survey different (randomized) respondents and because they ask different questions. The four cross-classification categories are also tabulated for traditional unmet need as a comparison column, with unwanted use defined as in subsection 2.5 (currently using and wanting a child within two years); current users who express no spacing or limiting preference form a residual category, and the switcher category does not apply.

#### 2.5.7 Covariates

All adjusted models control for the background characteristics measured in the common block: country (India vs. Kenya), survey language, age, education (completed university or vocational / adult education vs. below), marital status (married vs. not), and parity (any children vs. none). Country is included in all adjusted specifications because measured alignment differs between the two countries and the share of Kenyan respondents varies modestly across arms (65 to 71 percent), although this variation is not statistically significant (Table A2).

### 2.6 Cognitive Interviews

To complement the randomized experiment, we conducted cognitive interviews to examine the response processes underlying the alignment-determining questions and understand whether women interpret these questions as the indicators’ designers intended. Whereas the experiment measures how indicator choice affects the *prevalence* of measured alignment, the cognitive interviews seek to examine *why* a given question elicits the responses it does, and in particular whether the preference and switching items that distinguish the indicators carry their intended meaning for respondents. We followed standard cognitive interviewing methodology for the purposes of designing and pretesting questionnaires (Drennan, 2003), combining a paraphrase task (respondents restated each question in their own words) with concurrent and retrospective verbal probes targeting the specific terms on which the indicators turn.

The interview guide covered the items that operationalize each construct: 1) the use-level preference item used by PFM and PUC (“Do you currently want to be using any method to avoid pregnancy?”) and the method-specific item that distinguishes their Step 2 (“Do you want to be using this method right now?”); and 2) the hypothetical elicitation items used by CCC and CCU (“If you had the choice and ability to stop using your family planning method, would you choose to stop?” and the parallel switching item)^13^ It also probed the behavioral anchor common to all arms (“Are you currently using any method. . . ” / “Are you currently doing something or using any method. . . ”) and the key terms embedded in these items: *currently* / *right now*, *want*, *choice* and *ability*, *method* versus *family planning method*, *delay* versus *avoid*, and *future*. Respondents were also asked to compare paired short and long phrasings of selected items and to state which they preferred and why.

Participants were a purposive subsample of reproductive-age women (18-49, not currently pregnant) recruited through the same Nivi platform used for the experiment in India with interviews conducted in English or Hindi. Due to resource constraints, no cognitive interviews could be completed in Kenya. Interviews were conducted by phone in a private setting, audio-recorded with consent, and translated and transcribed for analysis; respondents were not asked to disclose their own contraceptive use or reproductive history beyond what they volunteered. The design was iterative and proceeded in two rounds: a first round administered the original question wording, and findings from that round informed targeted revisions that were re-tested in a second round. Both rounds were completed *before* the survey experiment was fielded, and the revisions they motivated were incorporated into the final experimental instrument. The cognitive interviews were conducted from December 2025 to February 2026 and the survey experiment was fielded from April to May 2026. The interviews thus served to detect and remedy comprehension problems in the alignment-determining items in advance, rather than to interpret the experimental results after the fact. Sampling continued toward thematic saturation, defined as the point at which additional interviews surfaced no new patterns of misunderstanding, ambiguity, or unintended interpretation (Fusch and Ness, 2015).

The analysis reported here draws on the India cognitive interviews: a first round with 11 English-speaking and 7 Hindi-speaking women, and a second round with 3 English-speaking women who re-tested the revised wording. Transcripts were analyzed thematically, organized first by construct and then by term. For each probed term we classified respondents’ comprehension as consistent with, partially consistent with, or inconsistent with the intended meaning, and we coded in particular whether the preference items were processed as ques-

## 3 Empirical Strategy

### 3.1 Identification

Because respondents are randomly assigned to one of the four measurement arms, the distribution of background characteristics is, in expectation, identical across arms. Any systematic difference in measured alignment across arms is therefore attributable to the indicator itself rather than to differences in the women being measured. The estimand of interest is the causal effect of *indicator choice*, the randomized factor, on the probability that a woman is classified as preference-aligned. We take preference-aligned fertility management (PFM, Arm 1) as the reference category throughout, so that each contrast is interpreted relative to PFM. All models adjust for the small number of pre-randomization covariates measured in the common screening block - country (Kenya vs. India), survey language (English), age, education (completed university or vocational / adult education), marital status (married), and parity (any children) - both to absorb residual chance imbalance (most notably the modest cross-arm variation in country composition) and to improve precision. Heteroskedasticity-robust standard errors are used in all specifications.

### 3.2 Main Specification

We denote *y_i_* as the binary alignment outcome for woman *i* that is equal to one if she is classified as aligned under her assigned arm’s indicator and zero otherwise, and we define *Arm_i_ ∈ {*1*, . . . ,* 4*}* as her randomized arm. We estimate a logit model of the form

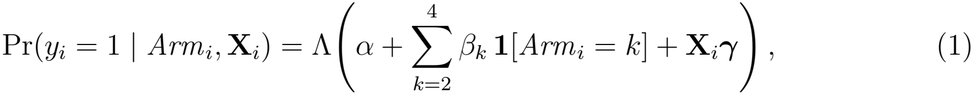

where Λ(*·*) is the logistic CDF, **1**[*·*] is the indicator function, the omitted category is PFM (so *β_k_* captures the shift in the log-odds of alignment for arm *k* relative to PFM), and **X***_i_* is the vector of covariates described above. We report the model both unadjusted (arm dummies only) and adjusted (including **X***_i_*). The omnibus null hypothesis that the four indicators yield the same alignment rate,

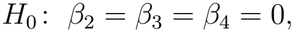

is assessed with a Wald test, which is distributed *χ*^2^ with three degrees of freedom under the null.

Because logit coefficients are not directly interpretable on the probability scale, we summarize the arm effects as adjusted average marginal effects (AMEs). For each non-reference arm *k*, the AME is the average over the estimation sample of the difference in predicted probability of alignment between assignment to arm *k* and assignment to PFM, holding each woman’s covariates at their observed values:

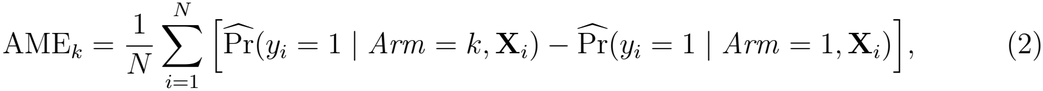

expressed in percentage points. We also report, for each arm, the model-implied predicted probability of alignment, obtained as the predictive margin from the adjusted logit in Equation (1).

### 3.3 Pairwise Comparisons and Multiple-Comparison Adjustment

The omnibus test and the PFM-referenced contrasts do not exhaust the comparisons of interest, since the substantive question is whether *any* pair of indicators yields different alignment rates. We therefore estimate all six pairwise differences in adjusted alignment probability. For transparency on the probability scale and to make the contrasts directly comparable, these are obtained from a linear probability model (LPM),

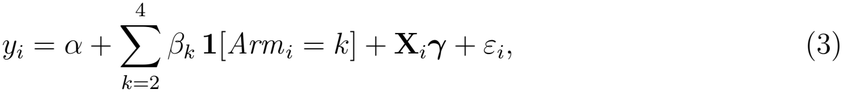

from which all (^4^_2_) = 6 pairwise contrasts are computed. Because evaluating six contrasts inflates the family-wise error rate, we report each contrast’s *p*-value three ways: unadjusted, Bonferroni-adjusted, and Sidak-adjusted across the six comparisons. As a companion, we also report the pairwise differences with Sidak-adjusted 95% confidence intervals, which are correspondingly widened to control the experiment-wise error rate.

### 3.4 Heterogeneity

We test whether the arm effects differ across the three subgroups specified in the trial registration, country (Kenya vs. India), parity (any children vs. none), and education (university or vocational / adult education vs. less). For each subgroup variable *g*, we fit a logit model that fully interacts arm assignment with the subgroup,

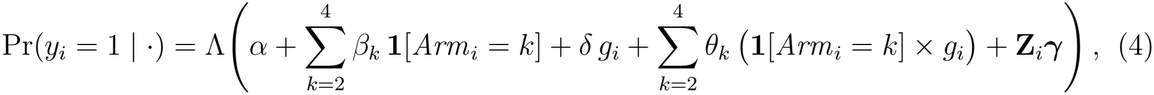

and conduct a joint Wald test of the null that all interaction terms are zero (*H*_0_ : *θ*_2_ = *θ*_3_ = *θ*_4_ = 0), distributed *χ*^2^ with three degrees of freedom. Here, **Z***_i_* represents the vector of covariates excluding the subgroup variable. Because three subgroup tests are conducted, we interpret them against a Bonferroni-corrected threshold across the three registered tests. To visualize the pattern, we report subgroup-specific predicted probabilities of alignment by arm, obtained from logit models stratified by subgroup level (equivalent in expectation to the interaction model used for the test).

### 3.5 Agreement with Traditional Measures

The cross-arm comparisons above are between-subjects, since each woman is observed under only one indicator. A separate question is how each new indicator agrees with the established measures *within* an arm, where the new indicator and the traditional measures are observed on the same respondents. This within-arm comparison is a paired (within-subject) one, so we summarize agreement with Cohen’s *κ* and test the equality of marginal prevalence with McNemar’s test. For each arm, we compute these against two traditional benchmarks constructed from the common-block fertility preferences and each arm’s current use question: i) *control concordance*, defined as the complement of any traditional discordance (unmet need or unwanted use); and ii) the *complement of unmet need* (“demand satisfied”). For a given arm, with *b* and *c* denoting the two off-diagonal cell counts of the 2*×*2 cross-tabulation of the alignment indicator against the benchmark, McNemar’s statistic is computed as (*b − c*)^2^*/*(*b* + *c*) and referred to a *χ*^2^ distribution with one degree of freedom. Low *κ* values indicate that the new indicator captures information distinct from the traditional measure; a significant McNemar test indicates that the two measures classify different overall proportions of women as aligned.

### 3.6 Placing Indicators on a Common Method-Specific Footing

The four indicators differ on two dimensions simultaneously, construct (method-specific vs. use-level) and elicitation strategy (direct vs. hypothetical), which confounds a simple comparison of their prevalences. To separate these dimensions, we re-estimate the analysis after re-constructing the two use-level indicators, CCC and CCU, under the method-specific definition used by PFM and PUC, in which a woman who does not want to be using her current method is treated as misaligned (the modified indicators *ccc_mod* and *ccu_mod* defined in section 2.5). We combine the unchanged PFM and PUC with the modified CCC and CCU into a single four-arm method-specific alignment outcome and re-run the logit, predicted-probability, and pairwise-contrast specifications of Equations (1)-(3), again with Bonferroni- and Sidak-adjusted *p*-values across the resulting contrasts. With construct now held constant across the four arms, residual differences between the direct elicitation indicators (PFM, PUC) and the hypothetical elicitation indicators (modified CCC, modified CCU) are interpreted as an elicitation strategy effect.

To quantify how much the method-specific re-construction changes each use-level indicator, we compare the original and modified versions within their own arms, a paired comparison, since both are computed for the same Arm 3 (CCC) and Arm 4 (CCU) respondents. We report the prevalence under each definition together with Cohen’s *κ* and a McNemar test of the change in marginal prevalence, computed as above.

### 3.7 Decomposition of Misalignment

The binary alignment outcome conceals *which kind* of misalignment an indicator identifies. To make this visible, we classify every respondent into one of five mutually exclusive categories defined by the cross-classification of preference and current use, with a separate switcher subcategory among current users: aligned wanted user, aligned wanted non-user, unmet need, unwanted use, and switcher (defined in section 2.5). Each indicator assigns respondents to these categories using its own preference and switching questions. We present the resulting category distributions as within-arm percentages, first pooled across both countries and then separately for India and Kenya, alongside traditional unmet need as a comparison column, for which unwanted use follows the subsection 2.5 definition (currently using and wanting a child within two years) and where current users with no stated spacing or limiting preference form a residual category. This decomposition is descriptive: it shows that indicators yielding similar binary alignment rates can nonetheless distribute the misaligned across substantively different categories.

## 4 Results

### 4.1 Descriptive Statistics and Randomization

Table A1 presents baseline characteristics across the four experimental arms. The analytic sample comprises 1,350 women across the four experimental arms (*n_PFM_* = 371, *n_PUC_* = 334, *n_CCC_* = 310, *n_CCU_* = 335).^14^ The sample is predominantly university or vocational / adult-educated (65-69 percent), and the majority of women are married (59-62 percent) and have had at least one child (77-81 percent). Current contraceptive use is high, ranging from 69 percent in the PFM arm to 78 percent in CCC.^15^

The four arms are well-balanced across most pre-randomization covariates, including marital status, education, parity, and contraceptive use reported at screening.^16^ Some variation in country composition remains, with the share of Kenyan respondents ranging from 71 percent in the PFM arm to 65 percent in the PUC arm. The pairwise balance tests in Table A2 show that this variation does not translate into broad covariate imbalance: of the 60 pairwise tests on pre-randomization covariates, five are significant at the 5 percent level, close to the three expected by chance. The one systematic difference is in fertility timing, where women in the CCU arm are more likely than women in each of the other three arms to want to wait two or more years before a next birth (28 percent, versus 19 to 21 percent; *p* = 0.008 to 0.027); CCC and CCU also differ on wanting no more children (*p* = 0.045), and PUC and CCU differ on age (*p* = 0.048). Joint tests on the background covariates and baseline use at screening do not reject balance for any of the six pairs at the 5 percent level (PFM-PUC, *p* = 0.083; PFM-CCC, *p* = 0.483; PFM-CCU, *p* = 0.159; PUC-CCC, *p* = 0.671; PUC-CCU, *p* = 0.313; CCC-CCU, *p* = 0.739); fertility preferences, which feed the traditional benchmarks and lie on the path to stated contraceptive preference, are reported for description but excluded from the joint tests and from the model covariates. Because measured alignment differs between Kenya and India (Table A10 reports the alignment outcome by country), even this modest variation in country composition could bias raw cross-arm mean comparisons, but not the adjusted models. All subsequent analyses therefore adjust for country, in addition to survey language, age, education, marital status, and parity; we also report unadjusted descriptive results (Table A3 and Table A4) for transparency.

### 4.2 Main Results

Table A3 reports unadjusted means of the alignment outcome by arm. The four indicators produce a wide range of alignment rates: the unadjusted prevalence of alignment is 55.0 percent for PFM, 75.0 percent for PUC, 35.3 percent for CCC, and 72.6 percent for CCU. PUC and CCU produce the highest unadjusted alignment prevalences, PFM falls about 18 to 20 percentage points (p.p.) below them, and CCC falls about 20 points below PFM. The pairwise t-tests in Table A4 show that every contrast is large and statistically significant (*p <* 0.001) except PUC versus CCU (2.4 p.p., *p* = 0.514).

Table A5 reports the unadjusted and adjusted logit estimates of the probability of alignment, with PFM as the reference category. The omnibus Wald test of arm equality is strongly rejected in both specifications (*χ*^2^ between 111 and 115, df = 3, *p <* 0.001), confirming significant differences in alignment prevalences across arms. The adjusted average marginal effects (AMEs) for the three non-PFM arms are all significant at *p <* 0.001: PUC is 21.2 p.p. higher than PFM, CCC is 18.8 p.p. lower, and CCU is 18.5 p.p. higher. Table A6 shows that all three PFM contrasts survive both Bonferroni and Sidak multiple-comparison adjustment at *p <* 0.001. The only pairwise contrast that fails to reach significance under adjustment is CCU vs PUC (Sidak *p* = 0.976), which captures the close proximity of the two highest prevalence indicators. Table A8 reports the adjusted predicted probabilities of alignment averaged over the observed covariate distribution: the adjusted prevalence of alignment under PFM is estimated at 54.3 percent, under PUC at 75.4 percent, under CCC at 35.5 percent, and under CCU at 72.7 percent, with non-overlapping confidence intervals between all groups except PUC and CCU.

Table A9 explores heterogeneity by presenting the joint Wald tests for arm-by-subgroup interactions. The country interaction is significant both at the conventional 0.05 level and after Bonferroni correction across the three registered tests (*χ*^2^(3) = 11.00, *p* = 0.012; threshold *p* = 0.0167), while the parity and education interactions are not (*p* = 0.230 and *p* = 0.052). As Table A10 shows, the country effect is concentrated in CCU and CCC, both of which show higher adjusted prevalence of alignment in Kenya than in India. The adjusted prevalence of CCU alignment is 63.7 percent in India versus 77.4 percent in Kenya (an approximately 14 p.p. gap), and the adjusted prevalence of CCC alignment is 24.6 percent in India versus 40.7 percent in Kenya (an approximately 16 p.p. gap). The direct elicitation indicators do not share this pattern: PUC is 4.3 p.p. higher in Kenya (76.9 versus 72.6 percent), while PFM is 8.5 p.p. lower in Kenya (52.3 versus 60.8 percent). The country heterogeneity is thus a meaningful feature of the data, concentrated in the hypothetical elicitation indicators (CCU and CCC), which register consistently higher alignment in Kenya, while the direct elicitation indicators (PFM and PUC) show smaller cross-country differences that run in opposite directions. Because survey language could itself drive part of this cross-country difference, all adjusted models control for the language in which the module was administered; the country effect therefore reflects residual between-country variation net of survey language, though language and country are necessarily correlated and we cannot fully separate translation effects from other contextual differences.

Table A11 and Table A12 report agreement statistics between each alignment indicator and two traditional measures of preference-behavior concordance: a control concordance measure that is defined as the complement of any discordance from unmet need or unwanted family planning (UFP) use (Table A11), and a measure that is the complement of unmet need, typically interpreted as “demand satisfied” (Table A12). The Cohen’s *κ* statistics of indicator agreement are small for every indicator. Against the control concordance measure, *κ* is 0.17 for PFM, 0.29 for PUC, 0.11 for CCC, and 0.28 for CCU. The *κ* statistics against the complement of unmet need in Table A12 follow a similar pattern: 0.17 for PFM, 0.23 for PUC, 0.06 for CCC, and 0.39 for CCU.^17^

To assess whether the indicators agree once they are placed under a common conceptual framework, we re-construct the CCC and CCU measures using the PFM/PUC method-specific definition, where any user who would prefer to switch methods is classified as discordant regardless of her use status. Placing the measures on a common method-specific footing reframes the original analysis. Table A13 reports the adjusted predicted probabilities of method-specific alignment by arm: PFM at 54.5 percent, PUC at 75.4 percent, modified CCC at 20.5 percent, and modified CCU at 20.3 percent. The PFM and PUC margins are essentially identical to their use-level values in Table A8 (54.3 and 75.4 percent); they move only trivially because the modified CCC and CCU coding changes item-level missingness, so this four-arm model is estimated on a slightly smaller pooled sample (*N* = 1, 152 versus *N* = 1, 160 in Table A8) and the PFM and PUC margins are re-averaged over that sample’s covariate distribution. The magnitude of the reconstruction is seen most directly in the within-arm *paired* comparison of Table A19, in which the original and modified definitions are computed on the *same* Arm 3 and Arm 4 respondents. Here, the modified coding lowers CCC alignment from 35.3 to 20.3 percent and CCU alignment from 72.6 to 20.5 percent, a 52.1 p.p. reduction for CCU. This CCU reduction reflects the fact that the unconditioned design captures the full population of users who would prefer to switch, a substantial group that the original use-level definition counted as aligned. The CCC reduction is smaller because the conditional skip pattern had already excluded much of the switcher population from the originally aligned pool. Notably, the modified CCC and CCU values sit close to the ITU adjusted estimate of 23.4 percent in Appendix B, suggesting that all three hypothetical elicitation indicators land near one another when held to a strict method-specific standard. The pairwise comparisons in Table A14 highlight the two-family structure with more clarity. Within the direct elicitation family (PFM and PUC), the 20.9 p.p. PUC-PFM gap is statistically significant under every multiple-comparison procedure (*p <* 0.001). Within the hypothetical elicitation family, the modified CCC and modified CCU produce essentially identical estimates, a 0.3 p.p. statistically insignificant gap (*p* = 0.94). All four cross-family contrasts are large (34 to 55 p.p.) and remain significant at *p <* 0.001 under every multiple comparison procedure. Conditional on a common method-specific definition, the hypothetical elicitation indicators classify substantially more women as discordant than the direct elicitation indicators do.

Country is the principal dimension on which the arms are imbalanced, and Kenya and India differ on the alignment outcome (Table A10), so we re-estimate the four-arm method-specific analysis separately within each country to confirm that the direct-versus-hypothetical pattern is not an artifact of pooling two heterogeneous settings. Table A15 and Table A16 report the adjusted predicted probabilities, and Table A17 and Table A18 the corresponding pairwise contrasts. The two-family structure is preserved in both settings: the direct elicitation indicators remain far higher than the hypothetical elicitation indicators (PFM and PUC at 60.3 and 72.6 percent in India, 52.3 and 76.9 percent in Kenya; modified CCC and modified CCU at 16.3 and 16.8 percent in India, 22.6 and 22.2 percent in Kenya), and within the hypothetical family the modified CCC and modified CCU estimates remain statistically indistinguishable in each country (a 0.3 p.p. gap in India, *p* = 0.96; a 0.5 p.p. gap in Kenya, *p* = 0.90). All four cross-family contrasts are large (30 to 56 p.p.) and significant at *p <* 0.001 under Bonferroni correction in both countries. The one contrast that is not stable across settings is the within-direct family PUC-PFM gap, which is 24.6 p.p. and significant in Kenya (*p_Bonf_ <* 0.001) but only 12.0 p.p. and not significant after correction in India (*p_unadj_* = 0.092, *p_Bonf_* = 0.551); the modified hypothetical measures also sit several points higher in Kenya than in India, echoing the country heterogeneity documented in Table A10 for the use-level indicators. The finding that holding the construct fixed, hypothetical elicitation yields substantially lower alignment than direct elicitation continues to hold within each country and is not therefore an artifact of pooling India and Kenya, though per-country cell sizes are modest (N = 373 in India, 779 in Kenya) and the within-country comparisons are, in turn, less precise.^18^

Table A19 quantifies the reclassification within each arm using paired agreement statistics. The CCC modification reclassifies a moderate share of women: prevalence falls from 35.3 percent to 20.3 percent, with a Cohen’s *κ* of 0.67 (indicating substantial agreement), and the McNemar test rejects equality of marginal prevalence at *p <* 0.001. The CCU modification is far more consequential: prevalence falls from 72.6 percent to 20.5 percent, with a *κ* of 0.18 (only slight agreement), and the McNemar test rejects at *p <* 0.001. The asymmetry between Arms 3 and 4 has a substantive interpretation. CCU’s unconditioned design reveals that approximately half of all Arm 4 respondents are current users who, when given the opportunity, express a preference to switch methods. CCC’s conditional design misses most of this group because the survey skip pattern routes women who say they would stop their method away from the switch question entirely, which is confirmed by the earlier findings.

Table A24 makes the structural mechanism directly visible among current users in the CCU arm. Of these users, 53.5 percent would both stop and switch, i.e. the cell that CCC’s conditional skip never reaches, because reporting that one would stop routes the respondent past the switch question. A further share would switch without stopping, which CCC can observe; the remainder are satisfied users or genuine would-be stoppers. CCC’s collapse of this margin is shown in Table A25, where the would-stop group, whose switch status is never elicited, accounts for roughly two-thirds of CCC-arm users and is coded as unwanted use by construction. The stop-and-switch share is especially large in India (73.7 percent of CCU-arm users), which is consistent with the country heterogeneity in Table A10.

Two quantitative diagnostics bear on whether CCU’s additional misalignment is an artifact of a more demanding elicitation. First, item non-response does not rise with the counterfactual framing. We note that the hypothetical switch item (CCU) is coded “don’t know” by 2.1 percent of its arm, against 5.7 percent for the direct method preference item (PUC), and any-item missingness is 5.7 percent in the CCU arm versus 12.9 percent in the PUC arm (Table A26). Second, analytic-*N* attrition is correspondingly lower for CCU than for PUC (10.7 versus 21.0 percent; Table A27). If anything, respondents answer the counterfactual switch question more readily than the direct “do you want this method” question, so the larger misaligned population CCU identifies cannot be attributed to its respondents disproportionately failing to answer.

### 4.3 Decomposition of Misalignment Categories

Table A20 through Table A22 decompose the binary alignment outcome into five mutually exclusive categories defined by the 2-by-2 classification of preference and current use alignment, with a separate switcher subcategory for current users who want to be using a method but do not want their current one.^19^ This decomposition reveals that the indicators differ not only in how many women they classify as misaligned but, more substantively, in which categories of misalignment they identify, a distinction that the binary outcome obscures.

Table A20 presents the pooled distribution across both countries. Among PFM respondents, misaligned women are more evenly distributed across unmet need (21.8 percent), unwanted use (10.3 percent), and switchers (13.6 percent), for a total of 45.7 percent misaligned. PUC produces a similar distribution but with a smaller misaligned share overall (9.3 percent unmet need, 9.3 percent unwanted use, and 7.8 percent switchers, yielding 26.4 percent total misaligned). The contraceptive concordance indicators produce more lopsided distributions. CCC categorizes slightly less than half of its sample (48.3 percent) as unwanted use (substantially more than any other indicator), which is consistent with the survey’s conditional skip pattern that routes women who say they would stop their method into a category that the CCC indicator must, by construction, code as unwanted use regardless of their underlying preference. CCU produces the inverse finding, whereby 51.4 percent of its sample is classified as switchers, with only 8.2 percent as unwanted use. CCC and CCU therefore identify roughly the same total proportion of misaligned women (about 80 percent in each) but distribute them across fundamentally different misalignment categories; for CCU, the switcher row (51.4 percent) is exactly the group that the original use-level definition counts as aligned. Traditional unmet need, now included as a comparison column, identifies 16.3 percent of the full sample as having unmet need and 11.0 percent as having unwanted use, with no switcher category by construction.

Table A21 and Table A22 stratify the analysis by country and reveal that the substantive findings are preserved in both contexts but with meaningful shifts in magnitude. Misalignment shares are systematically higher in India than in Kenya for most indicators, but the patterns that distinguish the indicators from one another remain stable. Moreover, the CCC arm continues to assign approximately half of its sample to unwanted use in both countries (50.6 percent in India, 47.3 percent in Kenya), while the CCU arm continues to assign approximately half to switching (45.7 percent and 54.5 percent, respectively). The country split therefore confirms that the CCC-CCU divergence is structural to the indicator design rather than driven by contextual factors that are specific to either country.

### 4.4 Cognitive Interview Findings

The cognitive interviews do not change the experimental estimates, but they supply the response-process evidence needed to interpret them.

First, they provide a candidate mechanism for the study’s central empirical finding that elicitation strategy moves measured alignment more than construct choice. The direct “want” items anchor respondents to their current situation and are frequently answered as behavioral questions, so they rarely surface a preference to deviate from the status quo. The hypothetical “if you could stop / switch” items instead license respondents to consider deviating, and were treated as genuine decisions. The large excess of women classified as misaligned under the hypothetical indicators (34 to 55 p.p. under a common method-specific definition; Table A14) is therefore consistent not with those indicators over-detecting, but with the direct indicators systematically under-detecting a switching preference that respondents hold but do not volunteer when asked directly.

Second, and as a corollary, the interviews caution against reading the direct elicitation indicators’ lower measured misalignment as the “true” alignment rate. Because the use-level “want” question is often not processed as a preference question at all, the high alignment recorded under PFM and PUC partly reflects a measurement property of the question, its tendency to be answered behaviorally, rather than a substantive finding that women’s preferences are in fact aligned with their behavior.

Third, the interviews clarify the construct comparison and support the manuscript’s modified indicator analysis. The method-specific distinction that separates PFM/PUC from CCC/CCU, wanting *this* method versus wanting *a* method, is one respondents struggle to draw, which is consistent with the experiment’s finding that this distinction is sensitive to how it is elicited. And because the “choice and ability” conditioning that defines CCC is largely not comprehended, the conditional skip is doing less of the work the design intends; this strengthens the interpretability case for the unconditioned measure (CCU) and for the reconstructed method-specific versions, and is consistent with the convergence of modified CCC and modified CCU once a common method-specific standard is imposed.

Fourth, the interviews reinforce the decision to treat ITU separately and to locate it in the appendix. The future orientation that the manuscript flags as introducing ambiguity is borne out directly as respondents anchor “future” to horizons ranging from days to a lifetime, so the numerical proximity between ITU and the modified hypothetical measures reflects the shared elicitation framing rather than a stable underlying construct.

Finally, the interviews surface measurement caveats that cut across all arms and that the quantitative estimates cannot reveal on their own: the situational reading of “current,” the unreliable capture of traditional and self-managed methods, and the spacing/permanence connotations of “family planning method.” Each is a potential source of systematic miscoding, the first two affecting the behavioral anchor and the switcher pool in every arm, and the third affecting the hypothetical elicitation items specifically. Together they indicate that the choice among indicators should weigh not only the prevalence each produces but also the comprehension burden each imposes, and they motivate the need for wording refinements in future iterations of these indicators.

## 5 Discussion

Three key findings emerge from the empirical analysis. First, the four indicators do not converge on a common alignment rate. Adjusted alignment prevalence ranges from 36 percent (CCC) to 75 percent (PUC), with PFM (54 percent) and CCU (73 percent) in between them. Statistical interchangeability holds for only one pair: the two hypothetical elicitation indicators, modified CCC and modified CCU, converge once both are placed on a common method-specific footing (a 0.3 p.p. gap, *p* = 0.94; Table A14). It does not extend to the other within-family pairs, where the two direct, method-specific indicators differ significantly (the PUC-PFM gap is 20.9 p.p., *p <* 0.001; Table A14), and the original use-level CCC and CCU differ sharply (35.3 versus 72.6 percent unadjusted; Table A3). Across conceptual families, by contrast, the differences are large and robust to multiple-comparison adjustment. Second, the construct distinction between the families is consequential: PFM and PUC operationalize alignment at the method-specific level, while CCC and CCU operationalize alignment at the use level. The indicators therefore measure conceptually distinct constructs, and the difference in alignment prevalences reflects, to some degree, this construct difference rather than disagreement about which women are preference-aligned. The agreement statistics in Table A11 and Table A12 support this interpretation, with CCU (the indicator closest in operational logic to traditional concordance) producing the highest agreement with the unmet need benchmark.

One within-family contrast that deserves attention is PFM and PUC, which share both a construct (method-specific) and an elicitation strategy (direct), yet differ by 20.9 p.p., a gap that reflects question design rather than construct. Table A23 localizes this difference, where most of the gap is already present at the use-level step (PFM classifies 68.8 percent of respondents as use-level aligned, against 83.0 percent for PUC) and widens only modestly once the method-specific criterion is applied. The two measures elicit the same use-level preference differently, where PFM elicits this preference from a single “Do you currently want to be using any method” item that is asked of all respondents, while PUC elicits the preference from separate items framed to users and non-users. PFM is also the only arm in which the preference item precedes the use item, and it is the arm in which the largest share of women who reported use at screening report non-use in the module (20.0 percent, against 10 to 12 percent in the other arms; Table A30), consistent with question order shaping both answers. In this light, the gap between these two indicators is best read as an anchoring or question order effect within a common construct and highlights how even nominally equivalent operationalizations of the same indicator can diverge substantially depending on how the preference is asked.

The construct distinction is consequential for how these results should be interpreted. A central question related to the use of these indicators going forward is how each indicator family treats *switchers*, those women who are using a method and want to be using a method, but do not want to be using their current method. PFM and PUC take a conservative approach by operationalizing alignment at the *method-specific* level, where a user who would prefer to switch methods is classified as discordant because her current behavior is not what she states she would prefer. In contrast, CCC and CCU take a more liberal approach, operationalizing alignment at the *contraceptive use* level; a user who prefers to switch is still classified as aligned because she wants to be using a method and is, in fact, using one (i.e., her use status is consistent with her preference). The wide range of alignment prevalences in Table A8 (36 to 75 percent) reflects this conceptual divide alongside differences in elicitation strategy. The CCC arm, while operationally in the use-level family, produces a substantially lower prevalence than CCU because the survey’s conditional skip pattern channels users who report a preference to stop their method away from the subsequent switch question, which effectively forces the assumption that “would stop” implies “would not switch,” an assumption that CCU’s unconditioned design corrects. A consensus has not yet been reached on which interpretation is more appropriate, and the choice has substantial empirical consequences. In our sample, applying the conservative method-specific approach to the CCC and CCU indicators (Table A19, within-arm paired comparison) reduces alignment prevalence from 35.3 to 20.3 percent for CCC and from 72.6 to 20.5 percent for CCU - a reduction of 52.1 p.p. in the latter case.

This reframing yields a substantive finding that the binary alignment outcome obscures: when the four indicators with directly comparable method-level questions are placed on a common method-specific footing, CCC and CCU identify a substantially larger misaligned population than PFM does. PFM classifies approximately 45.7 percent of its sample as misaligned (Table A8), while the modified CCC and modified CCU classify approximately 80 percent of their respective samples as misaligned (Table A13). A likely reason is that the hypothetical elicitation strategy used by CCC and CCU surfaces switching preferences that the direct elicitation strategy used by PFM does not. Specifically, PFM asks “Do you want to be using this method?” and accepts the status quo as the implicit reference point; a respondent must actively reject her current behavior to register discordance. CCC and CCU ask “If you could switch, would you?” and invite the respondent to consider alternatives. Because the modified CCC and modified CCU apply the same method-specific stop/switch rule, the two binary measures are near-identical classifiers, so their convergence (a 0.3 p.p. gap, *p* = 0.94; Table A14) is partly built in by construction. What the convergence does establish is that the two estimates, which are produced on separate randomized arms, agree on roughly 20 percent alignment, which supports the assertion that the figure reflects the elicitation strategy rather than the particular sample of one arm.

A more granular comparison reinforces this conclusion. PFM is itself constructed as a two-step indicator, whereby step 1 captures use-level alignment (whether a woman’s preference for use matches her current behavior) and step 2 conditions on method-specific alignment via the direct question “Do you want to be using this method right now?”. Comparing the step 1 to step 2 drop within PFM to the analogous modified drops in CCC and CCU clarifies where the elicitation effect operates. PFM’s step 1 alignment prevalence is 70.1 percent and its step 2 alignment prevalence (the final PFM measure) is 55.0 percent, a 15.0 p.p. drop that reflects the share of switchers PFM identifies. Because PFM’s step-2 question is posed only to current users (non-users retain their step-1 classification unchanged), this reclassification occurs entirely within the user subset, so the arm-level 15.0 p.p. drop understates method-level discordance among users specifically, where alignment falls from 86.1 percent to 65.6 percent. The analogous drop for CCC is 15.0 p.p. (35.3 to 20.3 percent), broadly comparable to PFM, while the CCU drop is 52.1 p.p. (72.6 to 20.5 percent), approximately three to four times larger than either PFM or CCC. Restricting attention to current users within each arm yields the same picture: PFM identifies 20.3 percent of its users as switchers, CCC at 17.5 percent (likely an underestimate given the conditional skip pattern), and CCU at 70.9 percent. PFM’s method-specific question is therefore not categorically less sensitive than CCC’s conditional switching question, but neither approaches the sensitivity of CCU’s unconditioned hypothetical framing. The elicitation effect described above is therefore not about whether the indicator asks any method-specific question at all (PFM does) but about how that question is framed, either directly (“Do you want this method?”) or counterfactually (“If you could switch, would you?”).

The same logic applies to PUC and completes the direct versus hypothetical elicitation comparison. On a common within-arm sample, PUC’s method-specific test reclassifies only 8.0 percent of its respondents as switchers, against 51.4 percent for CCU (Table A23). Both arms are randomized from one population, so a difference of this size between two elicitations of the same method-specific question is a property of the instruments rather than of the women. Here, the direct “do you want this method” framing surfaces almost no switching, while the counterfactual “would you switch” framing surfaces more than six times as much. This is the cleanest single statement of the elicitation effect, since it holds the construct exactly fixed.

The apparent convergence between ITU and the modified CCC and CCU estimates should not be taken to imply that the three indicators measure the same underlying construct. ITU’s future orientation introduces a fundamental ambiguity; a woman who expresses an intention to discontinue or switch at some point in the next 12 months may or may not hold that preference today, and stated future intentions are prone to “cheap talk” when they carry no immediate behavioral cost. The broader literature on preference-behavior alignment and person-centeredness in FP has, for this reason, focused on whether women’s current preferences are aligned with their current behavior, on the view that inferring present alignment is both more interpretable and more actionable than future intent. From this perspective, the numerical agreement between ITU and the modified CCC and CCU indicators reflects the elicitation effect we describe above rather than a substantive equivalence of constructs, and the methodological case for the modified CCC and CCU as preferred measures is stronger than the case for ITU.

This finding has direct implications for programs and policy. A central programmatic goal of preference-behavior alignment measurement is to identify women whose contraceptive behavior does not match their stated preferences, so that programs can support them in moving on either margin, either toward use if they currently want a method, or toward switching if their current method is not what they prefer. From this perspective, the most programmatically useful indicator is the one that is most *sensitive* to misalignment, in the sense that it identifies the largest pool of women who may benefit from intervention. On this criterion, the hypothetical elicitation indicators perform better than direct elicitation indicators. Because each woman is observed under only one indicator, this is a comparison of equivalent randomized groups rather than of the same individuals where the hypothetical elicitation arms classify a larger share of women as misaligned (34 to 55 p.p. more under a common method-specific definition; Table A14), and the additional misalignment they capture is concentrated among current users who would prefer to switch or discontinue, a category that direct elicitation largely leaves in the aligned group. Whether the additional identified women are realistically receptive to intervention is an open empirical question (some may be expressing hypothetical preferences that they would not act on), but they are, at minimum, the population that a switcher-targeted intervention would seek to reach. Moreover, method dissatisfaction is itself a programmatically actionable signal: a woman who is using a method but does not want her current one can be reached through counseling, method switching, or resupply. This reinforces the case for a method-specific measure that surfaces this group rather than a use-level measure that absorbs it into the aligned category. We take seriously the concern that not all of this surfaced preference is readily actionable.

A woman who says that she would switch may be constrained by a partner who refuses a given method, by contraceptive stockouts, or by a provider or facility that does not offer her preferred method, so that the discordance that the measure reveals is not one a program can always close. We read this not as an argument against the measure but as a statement of what it does and does not deliver. The unconditioned, method-specific measures identify the *upper bound* of potentially misaligned and therefore potentially intervenable women, the full population whose stated method preference diverges from their current use, before any feasibility screen is applied. The realized, actionable share lies below that bound, and locating it is a matter of pairing the preference signal with the supply-side and relational constraints that determine feasibility (Karra, 2024), which is a validation and program design question rather than a reason to prefer a measure that never elicits the preference in the first place. A measure that returns a lower estimate because it does not ask is not more programmatically useful; rather, it is only less informative about where the ceiling of potential misalignment lies.

An additional question is whether the FP measurement field should adopt the method-specific definition of alignment, more generally. There are three reasons for doing so. First, across the broader family of person-centered FP indicators, treating switchers as aligned versus misaligned is the single most substantively important classification choice, and operating under multiple definitions in the same measurement space will create a source of confusion in interpreting prevalence estimates across studies. Second, the method-specific definition identifies a larger pool of program-relevant misalignment. Third, a woman who reports that she does not want to be using her current method is, by her own stated preference, not in a state of preference-behavior alignment, even if she remains a method user. Treating her as aligned would subordinate her own stated preference to her observed behavior, which runs counter to the principle of reproductive autonomy that motivates person-centered measurement in the first place (Bhan et al., 2022; Upadhyay et al., 2014; Purdy, 2006): respecting a woman’s articulated method preference is part of what it means to measure whether her family planning use reflects her own choices. We acknowledge that the use-level definition has its own justifications, most notably that switching may not always be feasible in low-capacity settings, where “would prefer a different method” may reflect an aspirational preference rather than an actionable one. The consensus choice should therefore be made deliberately rather than by default.

The decomposition results in Table A20 through Table A22 provide further evidence that this is the right level of distinction to make. Indicators that produce similar binary alignment rates can categorize substantively different populations as misaligned. CCC and CCU produce similar method-specific alignment rates (20.5 versus 20.3 percent) but disagree on the composition of the misaligned: CCC places half of its sample in the unwanted use category and only 13.3 percent as switchers, while CCU places half in the switcher category and only 8 percent as unwanted users. Because the arms are randomized, the two groups are exchangeable, so this difference in the composition of misalignment is attributable to the one feature that differs by design, where CCC’s conditional skip routes users who report a preference to stop their method away from the switch question and into the unwanted use cell, where they can no longer be identified as switchers, whereas CCU asks the switch question of all current users. From a measurement standpoint, this is a strong argument for the unconditioned CCU design over the conditioned CCC design, independent of the broader switcher treatment question. From a programmatic standpoint, the CCC indicator may give a misleading signal about what kind of misalignment is most prevalent in a given population. Finally, the elicitation strategy result deserves emphasis in its own right. The gap between direct and hypothetical elicitation, even after holding the construct constant, suggests that survey question wording in FP measurement is itself a substantive determinant, and not merely a methodological detail. Direct questions accept the status quo as the implicit reference point and are likely to under-identify women who hold latent preferences for change but who have not actively considered acting on them. Hypothetical questions invite respondents to engage with counterfactual scenarios and surface preferences that direct questions may miss. The convergence of the modified CCC and CCU, estimated on separate randomized arms, on a common alignment rate of approximately 20 percent, with ITU close by at 23 percent, is consistent with this elicitation effect being more than idiosyncratic, although the two modified measures share a classification rule, and ITU measures a different construct. For population-level monitoring, this distinction matters considerably: estimates of contraceptive demand and program-relevant misalignment depend substantially on how the relevant questions are asked. As preference-behavior alignment indicators move toward wider use in population surveys, the choice of elicitation strategy deserves the same deliberate attention as the construct choice.

## 6 Conclusion

This study treated family planning measurement as the object of experimental evaluation, randomizing women in India and Kenya across four indicators of preference-behavior alignment to isolate how indicator choice shapes measured alignment. Two conclusions follow for the measurement field.

First, the field should converge on a single approach to measuring alignment, chosen deliberately rather than by default. Because the treatment of switchers is the most consequential classification decision, and because elicitation strategy affects measured alignment at least as much as construct choice, continuing to operate under multiple definitions will make prevalence estimates incomparable across studies. The case for a single standard does not by itself determine which measure should fill it; that is where our evidence speaks, and where our study’s constraints bind. On that question, our evidence favors a measure with two properties, one speaking to its construct and the other to its elicitation.

The first property is one of construct: the measure should define alignment at the method-specific level, treating a woman who does not want to be using her current method as misaligned. Such a woman is, by her own stated preference, not in a state of preference-behavior alignment, and a use-level definition that counts her as aligned subordinates her articulated preference to her observed behavior. The second property concerns how that preference is elicited and has two features that need to be taken into account. The preference should be elicited counterfactually, by inviting every current user to consider whether she would switch, rather than through a direct question about whether her current method is what she wants. Direct “want” questions accept the status quo as their implicit reference point, so a respondent’s latent preference to switch goes unrecorded unless she volunteers it. On the other hand, a counterfactual question surfaces those preferences, which is why method-specific indicators that elicit directly classify far fewer women as misaligned than those that elicit alignment counterfactually, holding the construct fixed. Moreover, that switch question should be posed to every current user rather than through a conditional skip: holding construct and elicitation strategy fixed, a conditional design channels women who would stop their method away from the switch question and into a category from which they can no longer be identified as switchers, so that a measure built on it systematically understates the switching population it is meant to capture. A measure that is both counterfactual and unconditioned avoids these two limitations and is correspondingly more sensitive to the margin on which we observe the most variation.

This programmatic framing should not, however, be turned into a reason to discount the preferences themselves. A stated preference to switch is indicative of a woman’s preference at the moment it is elicited, and under the person-centered framework that motivates these indicators, that is precisely the quantity that alignment is meant to capture; whether she would ultimately act on it is a separate matter. To treat a surfaced preference as less real because it was elicited hypothetically and carried no immediate behavioral cost would substitute our external judgment for her stated choice, the same subordination of articulated preference to observed behavior that person-centered measurement exists to avoid. On that criterion, the more sensitive measure is not over-detecting misalignment; rather, it is recording preferences that less sensitive designs fail to elicit at all. What remains genuinely open is narrower and program-facing: how a stated willingness to switch relates to subsequent contraceptive behavior (Karra, 2024; Cardona et al., 2024a), which bears on how programs forecast demand and allocate resources rather than on whether a woman’s preference counts. Establishing that relationship is a validation step that this study does not undertake. Existing evidence suggests that preferences measured at a single point can be a poor guide to later behavior; in Malawi, more than four in five women whose non-use was classified as demand driven were using a method within a year of an intervention that removed cost and access barriers (Karra, 2024; Karra et al., 2022). Our results establish that the measure is the most sensitive, that its sensitivity comes from identifiable design choices rather than from chance, and that the preferences it surfaces are women’s own; whether those elicited preferences also predict subsequent behavior, and how programs should weigh them if they do not, is the empirical question that remains.

This tension also points beyond the indicators themselves. The use-level definitions count a switcher as aligned because the underlying 2*×*2 framework asks only whether preference and use agree on the *extensive* margin, i.e., whether a woman who wants to use is in fact using.

But the margin on which we observe the most variation is the *intensive* one: not whether a woman uses, but whether she is using the method she would choose. An alignment framework organized solely around the extensive margin cannot represent this variation, which suggests that the field needs to move one step beyond the 2*×*2 framework toward a conception of alignment that treats method choice among users as a dimension of alignment in its own right.

These conclusions require further testing before any single measure is adopted at scale. Our estimates come from two settings and a single digital platform, and the within-country analyses, while preserving the central pattern, rest on modest per-country cell sizes. The sample was also weighted toward current users by design, which strengthens the comparisons among users, where the indicators diverge most, but leaves the non-use margin less precisely estimated. As a result, characterizing discordance among women who are not using a method but want to will require larger samples that are drawn in proportion to the population. Establishing which approach best serves person-centered measurement will require replication across a wider range of settings, populations, and survey modes, and, most importantly, validation of elicited switching preferences against women’s subsequent contraceptive behavior. As preference-based indicators move from conceptual proposals toward use in population monitoring, evidence of this kind is a prerequisite for measures that genuinely center women’s own contraceptive and reproductive preferences.

## Data Availability

All data produced in the present study are available upon reasonable request to the authors.

## 7 Acknowledgments

We are grateful to Madeleine Short Fabic, Apoorva Jadhav, Kaitlyn Patierno, Francis Onyango, David Canning, John Santelli, and Jennifer Hirsch for their valuable input and support. We also thank the International Union for the Scientific Study of Population (IUSSP) Panel on Rethinking Family Planning Measurement with a Rights- and Justice-Based Lens, and the many panel members whose discussions across the meetings the panel convened, from Mombasa to the Population Association of America (PAA) Annual Meetings to the International Population Conference (IPC) in Brisbane, Australia, helped shape and advance this project.

## 7.1 Ethical Considerations and Trial Registration

Ethical approval to conduct the study was received from the Columbia University Institutional Review Board (protocol number ACYY0849) and from the Population Council Institute (protocol number PCIIRB*\*2026-2027*\*003). This trial was registered at the American Economics Association Registry for randomized controlled trials on November 12, 2026 (AEARCTR-0020203). The trial was registered retrospectively, after data collection had been completed.

## A Appendix

**Figure A1:**
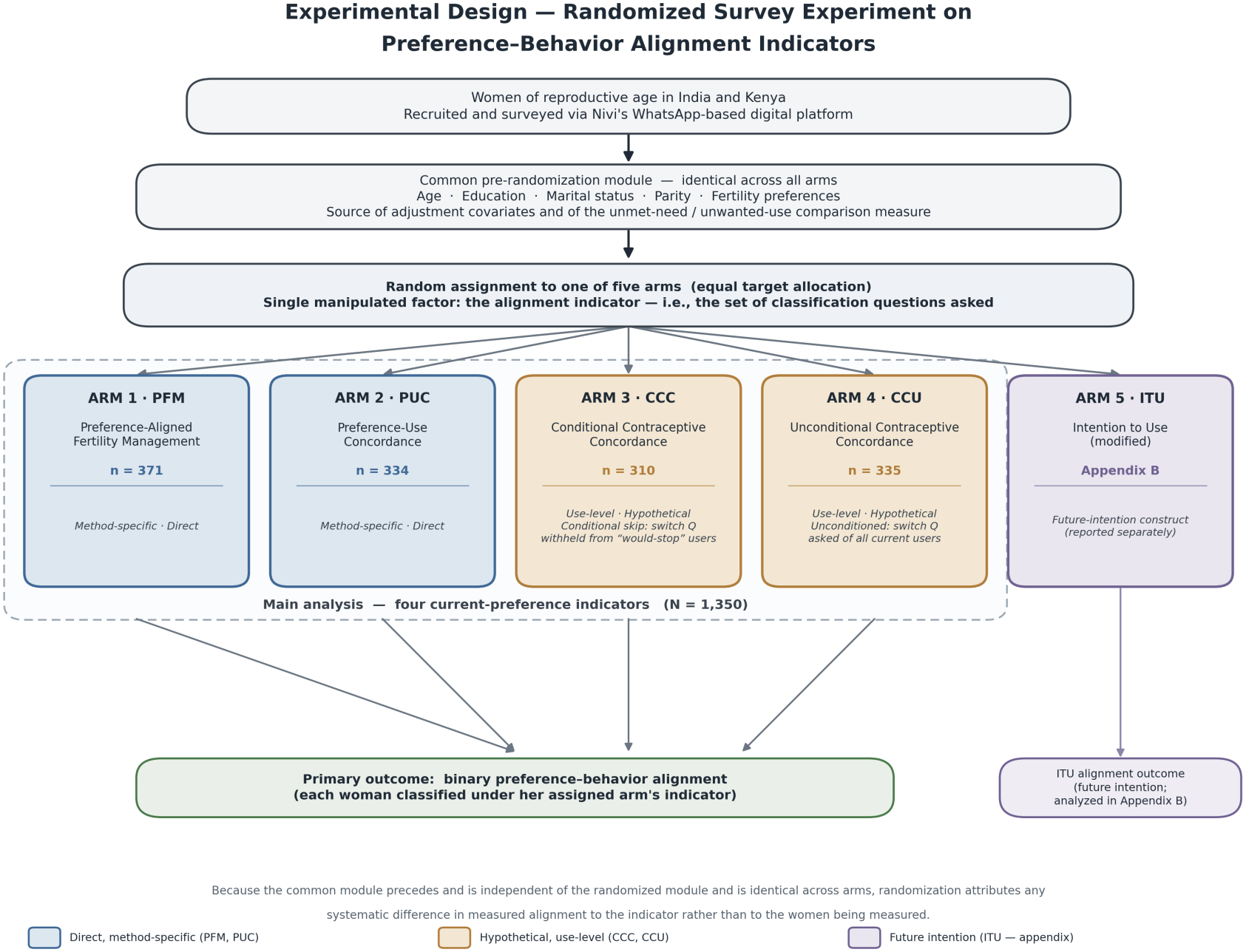
Experimental Design.

**Table A1:** Sample characteristics by arm.

|  | PFM |  | PUC |  | CCC |  | CCU |  |
|---|---|---|---|---|---|---|---|---|
| Country (Kenya = 1) | 0.714 | (0.452) | 0.647 | (0.479) | 0.668 | (0.472) | 0.651 | (0.477) |
| Language (English = 1) | 0.757 | (0.429) | 0.751 | (0.433) | 0.739 | (0.440) | 0.728 | (0.446) |
| Age (years) | 26.181 | (5.103) | 26.841 | (5.180) | 26.542 | (4.992) | 26.078 | (4.788) |
| University or Vocational / Adult Education (=1) | 0.664 | (0.473) | 0.645 | (0.479) | 0.687 | (0.464) | 0.663 | (0.474) |
| Marital Status (Married = 1) | 0.605 | (0.489) | 0.610 | (0.489) | 0.594 | (0.492) | 0.620 | (0.486) |
| Parity - Binary | 0.771 | (0.421) | 0.793 | (0.406) | 0.810 | (0.393) | 0.805 | (0.396) |
| Baseline FP use at screening (=1) | 0.849 | (0.358) | 0.817 | (0.387) | 0.829 | (0.377) | 0.793 | (0.405) |
| Current use of FP (=1) | 0.696 | (0.461) | 0.769 | (0.422) | 0.775 | (0.418) | 0.741 | (0.439) |
| Wants none / no more | 0.345 | (0.476) | 0.360 | (0.481) | 0.405 | (0.492) | 0.326 | (0.469) |
| Wants to wait 2+ years | 0.206 | (0.405) | 0.190 | (0.393) | 0.197 | (0.399) | 0.281 | (0.450) |
| Wants to space 2+ / limit | 0.552 | (0.498) | 0.550 | (0.498) | 0.602 | (0.490) | 0.607 | (0.489) |
| Unmet Need (=1) | 0.162 | (0.369) | 0.148 | (0.355) | 0.137 | (0.345) | 0.166 | (0.373) |
| Unwanted FP (=1) | 0.114 | (0.318) | 0.107 | (0.309) | 0.116 | (0.320) | 0.127 | (0.334) |
| Concordance, control (1 - discordance) (=1) | 0.724 | (0.448) | 0.746 | (0.436) | 0.747 | (0.435) | 0.707 | (0.456) |
| Observations | 371 |  | 334 |  | 310 |  | 335 |  |

*Note:* Standard deviations in parentheses.

**Table A2:** Pairwise balance tests across arms.

|  | PFM–PUC |  | PFM–CCC |  | PFM–CCU |  | PUC–CCC |  | PUC–CCU |  | CCC–CCU |  |
|---|---|---|---|---|---|---|---|---|---|---|---|---|
| Country (Kenya = 1) | 0.068<sup>*</sup> | (0.055) | 0.047 | (0.192) | 0.064<sup>*</sup> | (0.071) | -0.021 | (0.575) | -0.004 | (0.913) | 0.017 | (0.650) |
| Language (English = 1) | 0.006 | (0.856) | 0.019 | (0.577) | 0.030 | (0.366) | 0.013 | (0.710) | 0.024 | (0.481) | 0.011 | (0.749) |
| Age (years) | -0.661<sup>*</sup> | (0.089) | -0.361 | (0.352) | 0.103 | (0.783) | 0.299 | (0.455) | 0.763<sup>**</sup> | (0.048) | 0.464 | (0.230) |
| University or Vocational / Adult Education (=1) | 0.019 | (0.592) | -0.023 | (0.522) | 0.001 | (0.971) | -0.043 | (0.254) | -0.018 | (0.625) | 0.024 | (0.509) |
| Marital Status (Married = 1) | -0.004 | (0.909) | 0.012 | (0.754) | -0.014 | (0.697) | 0.016 | (0.678) | -0.010 | (0.788) | -0.026 | (0.497) |
| Parity - Binary | -0.022 | (0.483) | -0.039 | (0.215) | -0.034 | (0.263) | -0.017 | (0.592) | -0.013 | (0.685) | 0.004 | (0.890) |
| Baseline FP use at screening (=1) | 0.032 | (0.254) | 0.020 | (0.481) | 0.056<sup>*</sup> | (0.055) | -0.012 | (0.686) | 0.023 | (0.446) | 0.036 | (0.248) |
| Current use of FP (=1) | -0.073<sup>**</sup> | (0.029) | -0.079<sup>**</sup> | (0.021) | -0.045 | (0.189) | -0.006 | (0.868) | 0.028 | (0.400) | 0.034 | (0.320) |
| Wants none / no more | -0.015 | (0.695) | -0.060 | (0.126) | 0.019 | (0.603) | -0.045 | (0.265) | 0.034 | (0.375) | 0.079<sup>**</sup> | (0.045) |
| Wants to wait 2+ years | 0.016 | (0.602) | 0.009 | (0.773) | -0.075<sup>**</sup> | (0.027) | -0.007 | (0.827) | -0.091<sup>***</sup> | (0.008) | -0.084<sup>**</sup> | (0.016) |
| Wants to space 2+ / limit | 0.002 | (0.967) | -0.050 | (0.204) | -0.055 | (0.153) | -0.052 | (0.203) | -0.057 | (0.153) | -0.005 | (0.903) |
| Unmet Need (=1) | 0.014 | (0.620) | 0.025 | (0.389) | -0.004 | (0.893) | 0.011 | (0.719) | -0.018 | (0.538) | -0.029 | (0.330) |
| Unwanted FP (=1) | 0.008 | (0.763) | -0.001 | (0.957) | -0.013 | (0.617) | -0.009 | (0.734) | -0.021 | (0.436) | -0.012 | (0.671) |
| Concordance, control (1 - discordance) (=1) | -0.022 | (0.535) | -0.024 | (0.511) | 0.017 | (0.637) | -0.002 | (0.965) | 0.039 | (0.287) | 0.040 | (0.273) |
| Observations | 705 |  | 681 |  | 706 |  | 644 |  | 669 |  | 645 |  |
| Joint F-test p-value | 0.083 |  | 0.483 |  | 0.159 |  | 0.671 |  | 0.313 |  | 0.739 |  |
| Joint F-test N | 696 |  | 675 |  | 697 |  | 641 |  | 663 |  | 642 |  |

*Note:* p-values in parentheses. Joint F-test from regression of arm assignment on the background covariates (country, language, age, education, marital status, parity) and baseline use at screening within the pair. Fertility preferences and in-module measures (current use, unmet need, unwanted FP, concordance) are shown for description but excluded from the joint test. <sup>\*</sup> *p* < 0.10, <sup>\*\*</sup> *p* < 0.05, <sup>\*\*\*</sup> *p* < 0.01

**Table A3:**
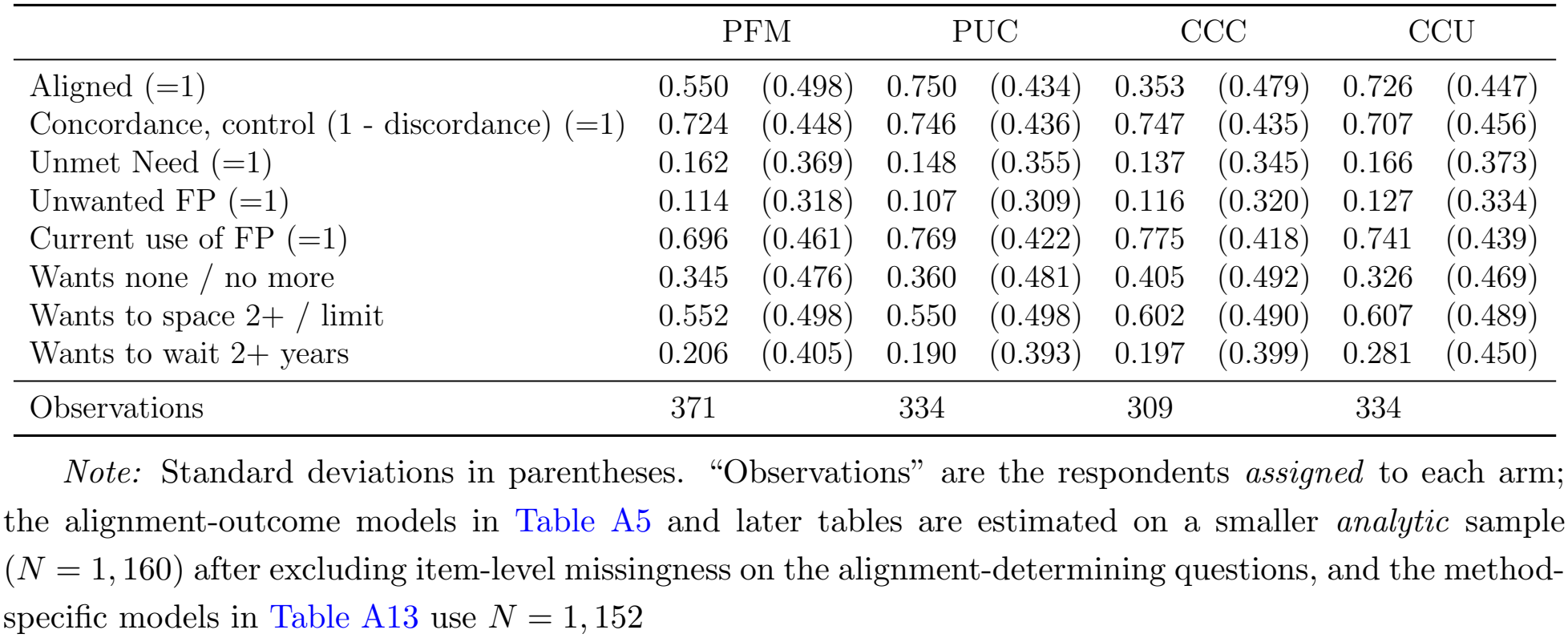
Means and standard deviations by arm.

**Table A4:** Pairwise differences in means with t-test p-values.

|  | PFM–PUC |  | PFM–CCC |  | PFM–CCU |  | PUC–CCC |  | PUC–CCU |  | CCC–CCU |  |
|---|---|---|---|---|---|---|---|---|---|---|---|---|
| Aligned (=1) | -0.200<sup>***</sup> | (0.000) | 0.198<sup>***</sup> | (0.000) | -0.175<sup>***</sup> | (0.000) | 0.397<sup>***</sup> | (0.000) | 0.024 | (0.514) | -0.373<sup>***</sup> | (0.000) |
| Concordance, control (1 - discordance) (=1) | -0.022 | (0.535) | -0.024 | (0.511) | 0.017 | (0.637) | -0.002 | (0.965) | 0.039 | (0.287) | 0.040 | (0.273) |
| Unmet Need (=1) | 0.014 | (0.620) | 0.025 | (0.389) | -0.004 | (0.893) | 0.011 | (0.719) | -0.018 | (0.538) | -0.029 | (0.330) |
| Unwanted FP (=1) | 0.008 | (0.763) | -0.001 | (0.957) | -0.013 | (0.617) | -0.009 | (0.734) | -0.021 | (0.436) | -0.012 | (0.671) |
| Current use of FP (=1) | -0.073<sup>**</sup> | (0.029) | -0.079<sup>**</sup> | (0.021) | -0.045 | (0.189) | -0.006 | (0.868) | 0.028 | (0.400) | 0.034 | (0.320) |
| Wants none / no more | -0.015 | (0.695) | -0.060 | (0.126) | 0.019 | (0.603) | -0.045 | (0.265) | 0.034 | (0.375) | 0.079<sup>**</sup> | (0.045) |
| Wants to space 2+ / limit | 0.002 | (0.967) | -0.050 | (0.204) | -0.055 | (0.153) | -0.052 | (0.203) | -0.057 | (0.153) | -0.005 | (0.903) |
| Wants to wait 2+ years | 0.016 | (0.602) | 0.009 | (0.773) | -0.075<sup>**</sup> | (0.027) | -0.007 | (0.827) | -0.091<sup>***</sup> | (0.008) | -0.084<sup>**</sup> | (0.016) |
| Observations | 705 |  | 680 |  | 705 |  | 643 |  | 668 |  | 643 |  |
| Joint F-test p-value | 0.004 |  | 0.000 |  | 0.005 |  | 0.000 |  | 0.344 |  | 0.000 |  |
| N | 537 |  | 554 |  | 580 |  | 491 |  | 517 |  | 534 |  |

*Note:* p-values in parentheses. Joint F-test from regression of arm assignment on all outcomes within the pair. <sup>\*</sup> *p* < 0.10, <sup>\*\*</sup> *p* < 0.05, <sup>\*\*\*</sup> *p* < 0.01

**Table A5:** Logit and AME estimates: probability of alignment by indicator (PFM = reference)

|  | Unadj. logit | Adj. logit | Adj. AME |
|---|---|---|---|
| main |  |  |  |
| PUC vs PFM | 0.896<sup>***</sup> | 0.964<sup>***</sup> | 0.212<sup>***</sup> |
|  | (0.181) | (0.185) | (0.039) |
| CCC vs PFM | -0.811<sup>***</sup> | -0.779<sup>***</sup> | -0.188<sup>***</sup> |
|  | (0.168) | (0.169) | (0.040) |
| CCU vs PFM | 0.771<sup>***</sup> | 0.820<sup>***</sup> | 0.185<sup>***</sup> |
|  | (0.171) | (0.174) | (0.038) |
| Kenya (vs India) |  | 0.104 |  |
|  |  | (0.212) |  |
| English language |  | 0.339 |  |
|  |  | (0.218) |  |
| Age (years) |  | -0.030<sup>**</sup> |  |
|  |  | (0.014) |  |
| University or Vocational / Adult Education |  | -0.089 |  |
|  |  | (0.141) |  |
| Married |  | 0.131 |  |
|  |  | (0.161) |  |
| Has 1+ children |  | 0.294 |  |
|  |  | (0.182) |  |
| Constant | 0.203<sup>*</sup> | 0.394 |  |
|  | (0.111) | (0.385) |  |
| Joint test of arm equality: *χ*<sup>2</sup> | 110.74 | 114.75 | 138.49 |
| degrees of freedom | 3 | 3 | 3 |
| p-value | 0.000 | 0.000 | 0.000 |
| Observations | 1168 | 1160 | 1160 |

*Note:* Robust standard errors in parentheses. Cols. 1-2 report logit coefficients; Col. 3 reports adjusted average marginal effects (proportions). <sup>\*</sup> *p* < 0.10, <sup>\*\*</sup> *p* < 0.05, <sup>\*\*\*</sup> *p* < 0.01

**Table A6:** Pairwise differences in alignment probability across indicators.

|  | Diff. |  |  |  |
|  | Diff | p_unadj | p_bonf | p_sidak |
|---|---|---|---|---|
| PUC vs PFM | 0.212 | 0.000 | 0.000 | 0.000 |
| CCC vs PFM | -0.188 | 0.000 | 0.000 | 0.000 |
| CCU vs PFM | 0.184 | 0.000 | 0.000 | 0.000 |
| CCC vs PUC | -0.400 | 0.000 | 0.000 | 0.000 |
| CCU vs PUC | -0.027 | 0.464 | 1.000 | 0.976 |
| CCU vs CCC | 0.373 | 0.000 | 0.000 | 0.000 |

*Note:* Each row is the row arm minus the column arm. Estimates from a linear probability model adjusting for country, language, age, education, marital status, and parity. p-values: unadjusted, Bonferroni-adjusted, and Sidak-adjusted (across the 6 pairwise contrasts).

**Table A7:** Pairwise differences with Sidak-adjusted 95% confidence intervals.

|  | Diff. |  |  |
|  | Diff | ci_lower | ci_upper |
|---|---|---|---|
| PUC vs PFM | 0.212 | 0.109 | 0.314 |
| CCC vs PFM | -0.188 | -0.293 | -0.083 |
| CCU vs PFM | 0.184 | 0.084 | 0.285 |
| CCC vs PUC | -0.400 | -0.503 | -0.297 |
| CCU vs PUC | -0.027 | -0.126 | 0.071 |
| CCU vs CCC | 0.373 | 0.272 | 0.473 |

*Note:* Confidence intervals are widened to control the experimentwise error rate via Sidak’s correction across the 6 pairwise contrasts.

**Table A8:**
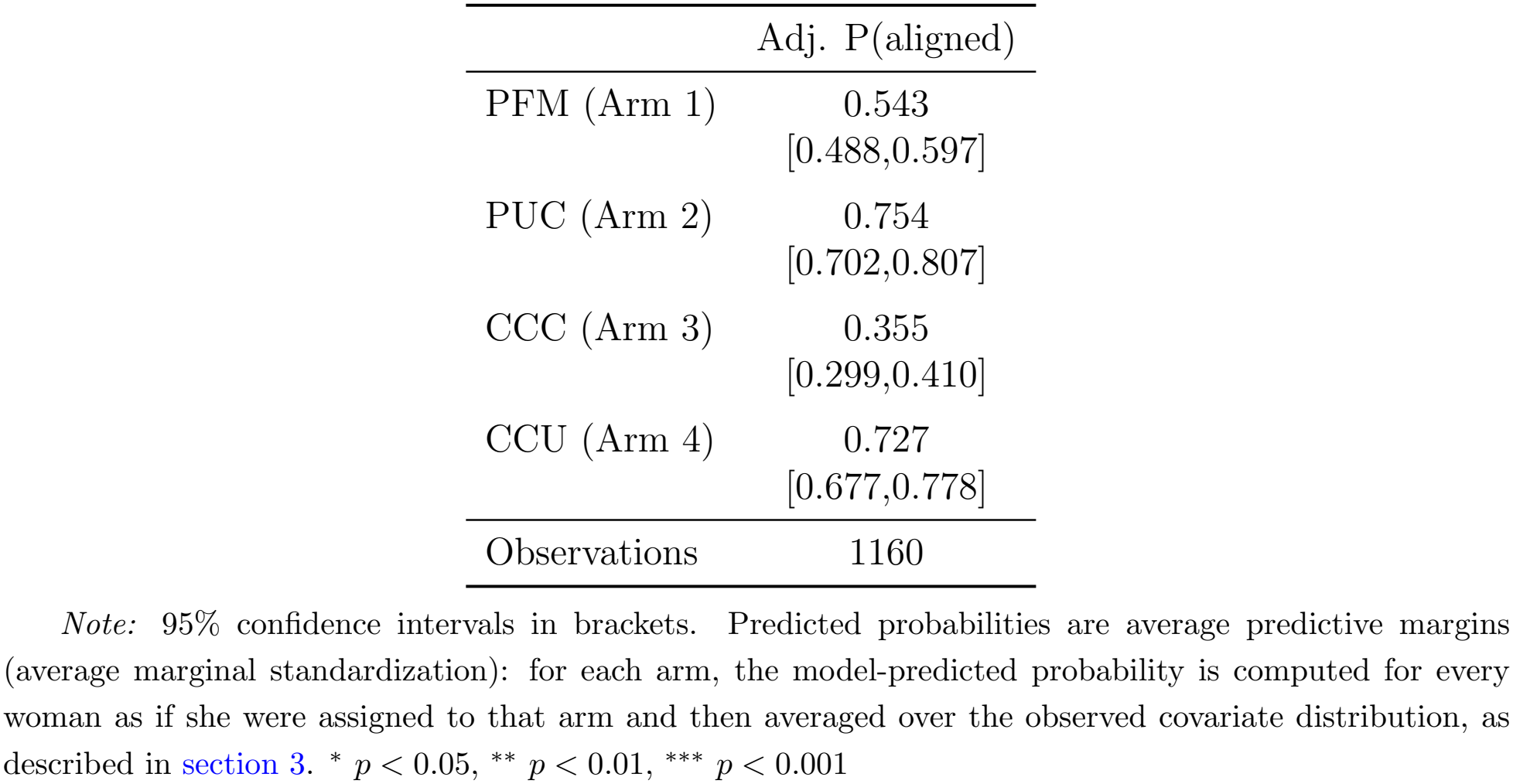
Adjusted probability of alignment by indicator.

|  | Adj. P(aligned) |
|---|---|
| PFM (Arm 1) | 0.543 |
|  | [0.488,0.597] |
| PUC (Arm 2) | 0.754 |
|  | [0.702,0.807] |
| CCC (Arm 3) | 0.355 |
|  | [0.299,0.410] |
| CCU (Arm 4) | 0.727 |
|  | [0.677,0.778] |
| Observations | 1160 |

*Note:* 95% confidence intervals in brackets. Predicted probabilities are average predictive margins (average marginal standardization): for each arm, the model-predicted probability is computed for every woman as if she were assigned to that arm and then averaged over the observed covariate distribution, as described in section 3. <sup>\*</sup> *p* < 0.05, <sup>\*\*</sup> *p* < 0.01, <sup>\*\*\*</sup> *p* < 0.001

**Table A9:**
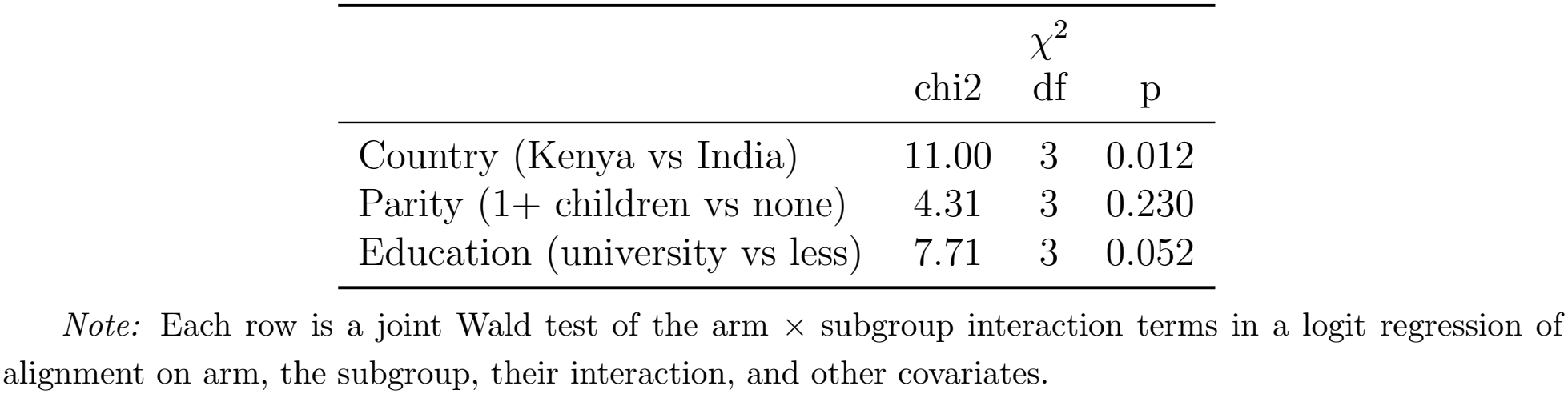
Joint Wald tests of heterogeneity in arm effects by subgroup.

**Table A10:** Predicted probability of alignment by arm and subgroup.

|  | India |  |  |  |  |  |
|  | India | Kenya | NoKids | OneKids | LessUni | Uni |
|---|---|---|---|---|---|---|
| PFM | 0.608 | 0.523 | 0.488 | 0.556 | 0.645 | 0.489 |
| PUC | 0.726 | 0.769 | 0.733 | 0.760 | 0.714 | 0.778 |
| CCC | 0.246 | 0.407 | 0.281 | 0.375 | 0.389 | 0.339 |
| CCU | 0.637 | 0.774 | 0.800 | 0.710 | 0.707 | 0.737 |

*Note:* Predicted probabilities from logit models stratified by subgroup, adjusting for other covariates.

**Table A11:** Alignment indicator vs control concordance within each arm.

|  | P(aligned) |  |  |  |
|  | p_align | p_concord | kappa | mcnemar_p |
|---|---|---|---|---|
| PFM (Arm 1) | 0.550 | 0.724 | 0.172 | 0.000 |
| PUC (Arm 2) | 0.750 | 0.746 | 0.294 | 1.000 |
| CCC (Arm 3) | 0.353 | 0.747 | 0.109 | 0.000 |
| CCU (Arm 4) | 0.726 | 0.707 | 0.277 | 0.275 |

*Note:* Both measures are observed on the same respondents within each arm. Cohen’s *κ* measures agreement between the two binary classifications; low values indicate the measures capture different information. McNemar’s test compares the marginal prevalence of the two measures (paired binary).

**Table A12:** Alignment indicator vs concordance by unmet need within each arm.

|  | P(aligned) |  |  |  |
|  | p_align | demand_satisfied | kappa | mcnemar_p |
|---|---|---|---|---|
| PFM (Arm 1) | 0.550 | 0.838 | 0.173 | 0.000 |
| PUC (Arm 2) | 0.750 | 0.852 | 0.232 | 0.003 |
| CCC (Arm 3) | 0.353 | 0.863 | 0.058 | 0.000 |
| CCU (Arm 4) | 0.726 | 0.834 | 0.394 | 0.000 |

*Note:* Both measures are observed on the same respondents within each arm. Cohen’s *κ* measures agreement between the two binary classifications; low values indicate the measures capture different information. McNemar’s test compares the marginal prevalence of the two measures (paired binary).

**Table A13:**
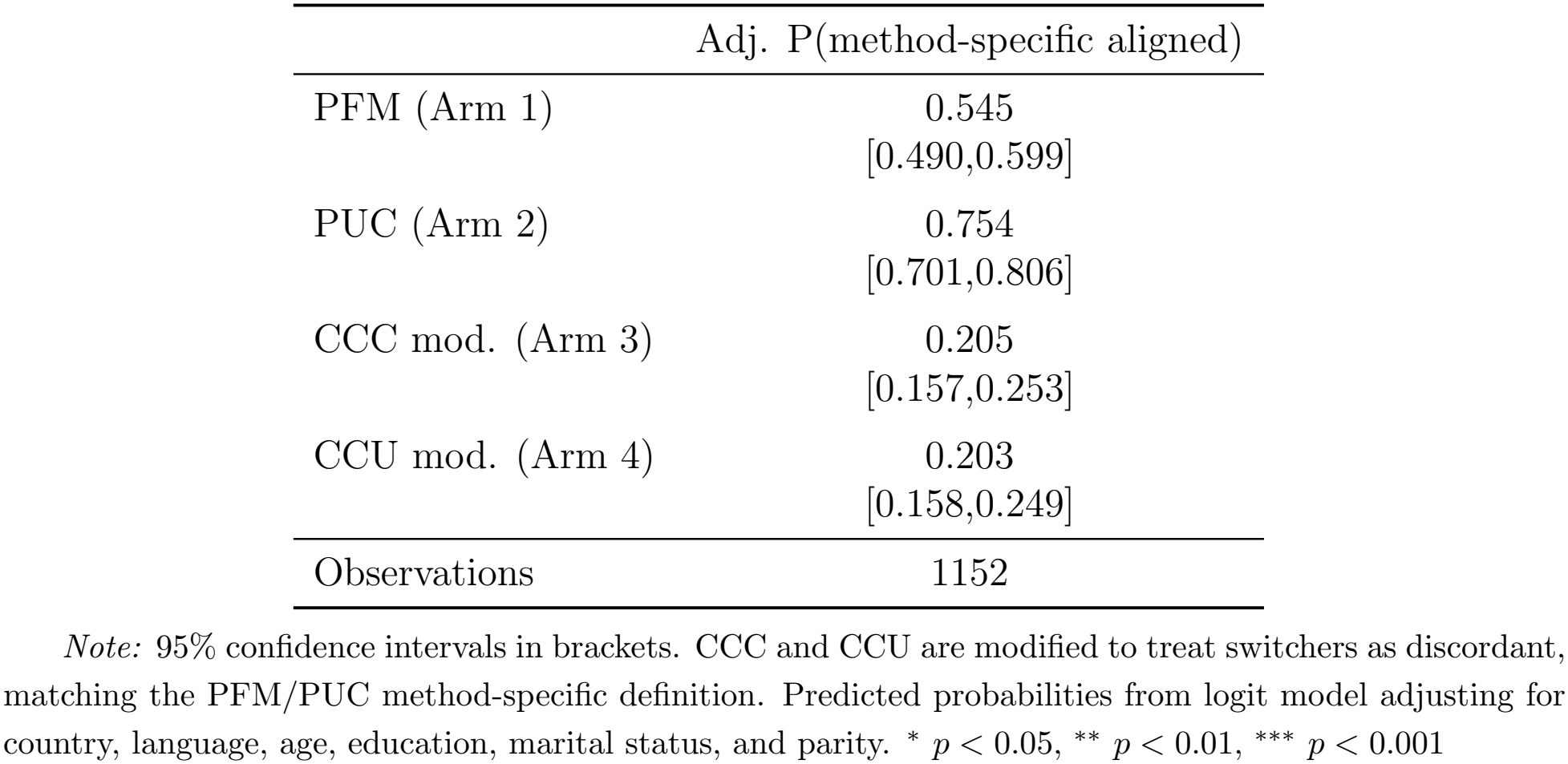
Method-specific alignment: predicted probability by indicator.

|  | Adj. P(method-specific aligned) |
|---|---|
| PFM (Arm 1) | 0.545 |
|  | [0.490,0.599] |
| PUC (Arm 2) | 0.754 |
|  | [0.701,0.806] |
| CCC mod. (Arm 3) | 0.205 |
|  | [0.157,0.253] |
| CCU mod. (Arm 4) | 0.203 |
|  | [0.158,0.249] |
| Observations | 1152 |

*Note:* 95% confidence intervals in brackets. CCC and CCU are modified to treat switchers as discordant, matching the PFM/PUC method-specific definition. Predicted probabilities from logit model adjusting for country, language, age, education, marital status, and parity. <sup>\*</sup> *p* < 0.05, <sup>\*\*</sup> *p* < 0.01, <sup>\*\*\*</sup> *p* < 0.001

**Table A14:** Pairwise differences in method-specific alignment probability.

|  | Diff. |  |  |  |
|  | Diff | p_unadj | p_bonf | p_sidak |
|---|---|---|---|---|
| PUC vs PFM | 0.209 | 0.000 | 0.000 | 0.000 |
| CCC (mod.) vs PFM | -0.340 | 0.000 | 0.000 | 0.000 |
| CCU (mod.) vs PFM | -0.342 | 0.000 | 0.000 | 0.000 |
| CCC (mod.) vs PUC | -0.548 | 0.000 | 0.000 | 0.000 |
| CCU (mod.) vs PUC | -0.551 | 0.000 | 0.000 | 0.000 |
| CCU (mod.) vs CCC (mod.) | -0.003 | 0.941 | 1.000 | 1.000 |

*Note:* CCC and CCU are modified to treat switchers as discordant. Linear probability model adjusting for country, language, age, education, marital status, and parity.

**Table A15:** Method-specific alignment by indicator: India only.

|  | Adj. P(method-specific aligned): India |
|---|---|
| PFM (Arm 1) | 0.603 |
|  | [0.499,0.708] |
| PUC (Arm 2) | 0.726 |
|  | [0.636,0.817] |
| CCC mod. (Arm 3) | 0.163 |
|  | [0.085,0.242] |
| CCU mod. (Arm 4) | 0.168 |
|  | [0.098,0.239] |
| Observations | 373 |

*Note:* 95% confidence intervals in brackets. Sample restricted to India. Logit adjusting for language, age, education, marital status, and parity (country omitted, constant within stratum). Per-country cell sizes are modest; interpret with caution. <sup>\*</sup> *p* < 0.05, <sup>\*\*</sup> *p* < 0.01, <sup>\*\*\*</sup> *p* < 0.001

**Table A16:** Method-specific alignment by indicator: Kenya only.

|  | Adj. P(method-specific aligned): Kenya |
|---|---|
| PFM (Arm 1) | 0.523 |
|  | [0.461,0.586] |
| PUC (Arm 2) | 0.769 |
|  | [0.705,0.833] |
| CCC mod. (Arm 3) | 0.226 |
|  | [0.166,0.286] |
| CCU mod. (Arm 4) | 0.222 |
|  | [0.163,0.281] |
| Observations | 779 |

*Note:* 95% confidence intervals in brackets. Sample restricted to Kenya. Logit adjusting for language, age, education, marital status, and parity (country omitted, constant within stratum). Per-country cell sizes are modest; interpret with caution. <sup>\*</sup> *p* < 0.05, <sup>\*\*</sup> *p* < 0.01, <sup>\*\*\*</sup> *p* < 0.001

**Table A17:** Pairwise differences in method-specific alignment: India only.

|  | Diff. |  |  |
|  | Diff | p_unadj | p_bonf |
|---|---|---|---|
| PUC vs PFM | 0.120 | 0.092 | 0.551 |
| CCC (mod.) vs PFM | -0.440 | 0.000 | 0.000 |
| CCU (mod.) vs PFM | -0.438 | 0.000 | 0.000 |
| CCC (mod.) vs PUC | -0.561 | 0.000 | 0.000 |
| CCU (mod.) vs PUC | -0.558 | 0.000 | 0.000 |
| CCU (mod.) vs CCC (mod.) | 0.003 | 0.961 | 1.000 |

*Note:* Sample restricted to India. Linear probability model; country omitted (constant within stratum). Bonferroni adjustment across the six within-country contrasts.

**Table A18:** Pairwise differences in method-specific alignment: Kenya only.

|  | Diff. |  |  |
|  | Diff | p_unadj | p_bonf |
|---|---|---|---|
| PUC vs PFM | 0.246 | 0.000 | 0.000 |
| CCC (mod.) vs PFM | -0.297 | 0.000 | 0.000 |
| CCU (mod.) vs PFM | -0.302 | 0.000 | 0.000 |
| CCC (mod.) vs PUC | -0.543 | 0.000 | 0.000 |
| CCU (mod.) vs PUC | -0.548 | 0.000 | 0.000 |
| CCU (mod.) vs CCC (mod.) | -0.005 | 0.902 | 1.000 |

*Note:* Sample restricted to Kenya. Linear probability model; country omitted (constant within stratum). Bonferroni adjustment across the six within-country contrasts.

**Table A19:** Agreement between original and modified concordance measures.

|  | P(original) |  |  |  |
|  | p_orig | p_mod | kappa | mcnemar_p |
|---|---|---|---|---|
| CCC (Arm 3) | 0.353 | 0.203 | 0.670 | 0.000 |
| CCU (Arm 4) | 0.726 | 0.205 | 0.184 | 0.000 |

*Note:* Original counts switchers as preference-aligned (use-level definition). Modified counts switchers as discordant (method-specific definition).

**Table A20:** Distribution of respondents by alignment category and indicator (percentages)

|  | PFM |  |  |  |  |
|  | PFM | PUC | CCC | CCU | UnmetNeed |
|---|---|---|---|---|---|
| Aligned: wanted user (satisfied) | 43.2 | 58.7 | 14.4 | 12.9 | 41.9 |
| Aligned: wanted non-user | 11.2 | 14.9 | 5.9 | 7.8 | 11.4 |
| Misaligned: unmet need | 21.8 | 9.3 | 18.1 | 19.7 | 16.3 |
| Misaligned: unwanted use | 10.3 | 9.3 | 48.3 | 8.2 | 11.0 |
| Misaligned: switcher | 13.6 | 7.8 | 13.3 | 51.4 | 0.0 |
| Using, no stated fertility-timing demand | 0.0 | 0.0 | 0.0 | 0.0 | 19.4 |
| Observations (N) | 331.0 | 269.0 | 271.0 | 294.0 | 1405.0 |

*Note:* Each column reports the percentage of respondents in the relevant arm (or full sample for Unmet Need) classified into each category. The Unmet Need column applies the unwanted use definition from subsection 2.5 (currently using and wanting a child within two years), which is consistent with Table A1 and Table A3, and current users with no stated spacing or limiting preference are reported in the residual category.

**Table A21:** Distribution of respondents by alignment category and indicator: India (percentages)

|  | PFM |  |  |  |  |
|  | PFM | PUC | CCC | CCU | UnmetNeed |
|---|---|---|---|---|---|
| Aligned: wanted user (satisfied) | 34.1 | 43.9 | 4.5 | 1.9 | 43.8 |
| Aligned: wanted non-user | 25.3 | 26.5 | 11.2 | 15.2 | 11.2 |
| Misaligned: unmet need | 16.5 | 13.3 | 27.0 | 30.5 | 30.9 |
| Misaligned: unwanted use | 15.4 | 10.2 | 50.6 | 6.7 | 6.1 |
| Misaligned: switcher | 8.8 | 6.1 | 6.7 | 45.7 | 0.0 |
| Using, no stated fertility-timing demand | 0.0 | 0.0 | 0.0 | 0.0 | 8.0 |
| Observations (N) | 91.0 | 98.0 | 89.0 | 105.0 | 489.0 |

*Note:* Each column reports the percentage of respondents in the relevant arm (or full sample for Unmet Need) classified into each category. The Unmet Need column applies the unwanted use definition from subsection 2.5 (currently using and wanting a child within two years), which is consistent with Table A1 and Table A3, and current users with no stated spacing or limiting preference are reported in the residual category.

**Table A22:** Distribution of respondents by alignment category and indicator: Kenya (percentages)

|  | PFM |  |  |  |  |
|  | PFM | PUC | CCC | CCU | UnmetNeed |
|---|---|---|---|---|---|
| Aligned: wanted user (satisfied) | 46.7 | 67.3 | 19.2 | 19.0 | 40.9 |
| Aligned: wanted non-user | 5.8 | 8.2 | 3.3 | 3.7 | 11.5 |
| Misaligned: unmet need | 23.8 | 7.0 | 13.7 | 13.8 | 8.5 |
| Misaligned: unwanted use | 8.3 | 8.8 | 47.3 | 9.0 | 13.6 |
| Misaligned: switcher | 15.4 | 8.8 | 16.5 | 54.5 | 0.0 |
| Using, no stated fertility-timing demand | 0.0 | 0.0 | 0.0 | 0.0 | 25.4 |
| Observations (N) | 240.0 | 171.0 | 182.0 | 189.0 | 916.0 |

*Note:* Each column reports the percentage of respondents in the relevant arm (or full sample for Unmet Need) classified into each category. The Unmet Need column applies the unwanted use definition from subsection 2.5 (currently using and wanting a child within two years), which is consistent with Table A1 and Table A3, and current users with no stated spacing or limiting preference are reported in the residual category.

**Table A23:** Use-level vs. method-specific alignment and the switcher gap, by indicator.

|  | Use-level |  |  |  |
|  | UseLevel | MethodLevel | Gap | N |
|---|---|---|---|---|
| PFM (Arm 1) | 68.8 | 55.0 | 13.8 | 327 |
| PUC (Arm 2) | 83.0 | 75.0 | 8.0 | 264 |
| CCC (Arm 3) | 33.6 | 20.3 | 13.3 | 271 |
| CCU (Arm 4) | 72.1 | 20.7 | 51.4 | 294 |

*Note:* Use-level counts a would-be switcher as aligned; method-specific counts her as discordant. The gap is the share of the within-arm sample reclassified by the method-specific test, i.e. the switchers each instrument surfaces. Both columns are computed on the common within-arm sample with both classifications non-missing, so the figures differ marginally from the own-sample in-text values of Section 5.

**Table A24:**
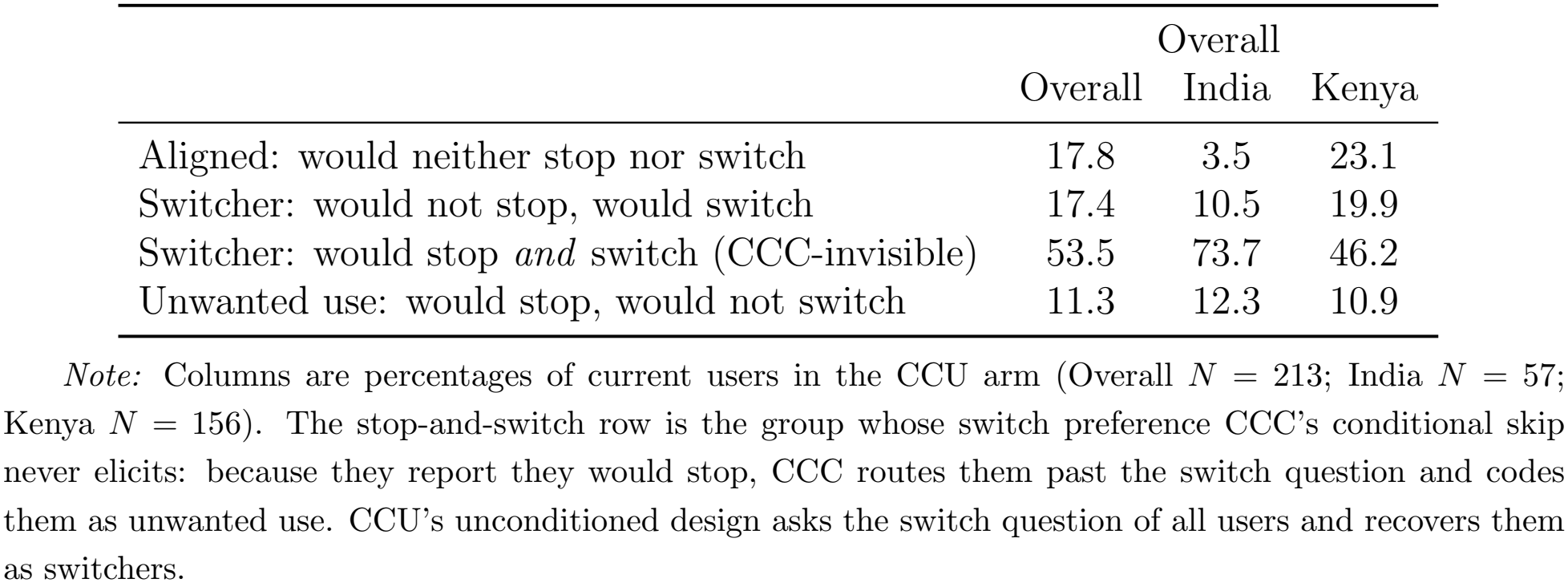
Composition of CCU-arm current users: the stop-and-switch group CCC cannot observe.

**Table A25:**
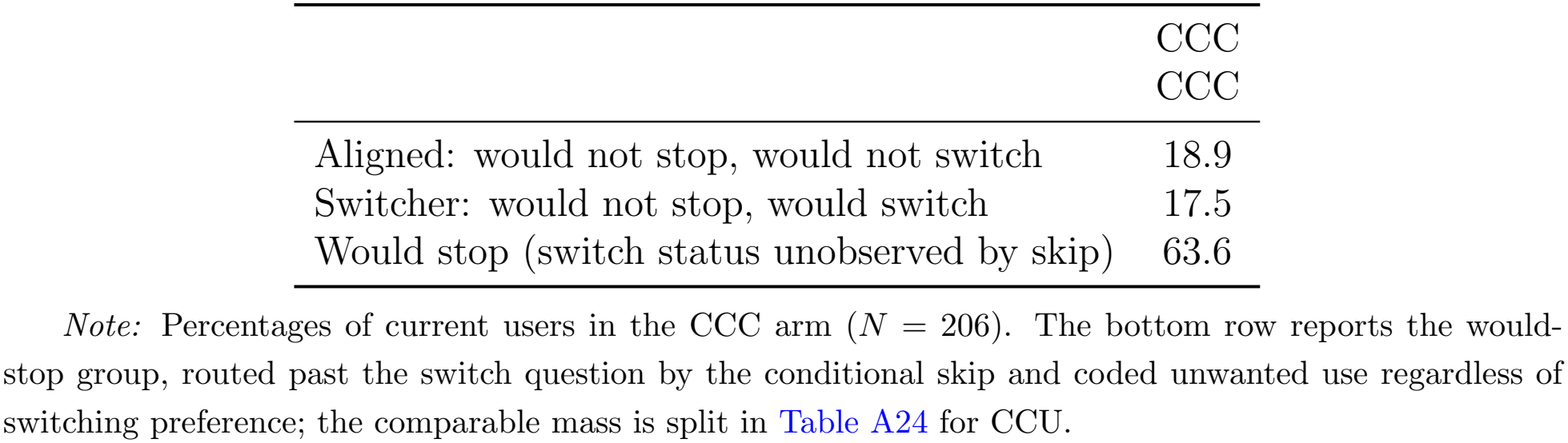
CCC-arm current users: switch status is unobserved for the would-stop group.

|  | CCC |
|  | CCC |
|---|---|
| Aligned: would not stop, would not switch | 18.9 |
| Switcher: would not stop, would switch | 17.5 |
| Would stop (switch status unobserved by skip) | 63.6 |

*Note:* Percentages of current users in the CCC arm (*N* = 206). The bottom row reports the would-stop group, routed past the switch question by the conditional skip and coded unwanted use regardless of switching preference; the comparable mass is split in Table A24 for CCU.

**Table A26:** Item-level *don’t know* rate, by item role: direct (PUC) vs. hypothetical (CCU) elicitation.

|  | PUC (%) |  |
|  | PUC | CCU |
|---|---|---|
| Behavioral anchor (currently using?) | 1.2 | 0.6 |
| Use preference (PUC) / would stop (CCU) | 4.2 | 2.7 |
| Method preference (PUC) / would switch (CCU) | 5.7 | 2.1 |
| Non-user preference item | 2.4 | 0.9 |
| Any arm item missing (respondent-level) | 12.9 | 5.7 |

*Note:* Percent coded *don’t know* within the assigned arm (PUC *N* = 334; CCU *N* = 335); there were no refusals on these items. Contrary to the expectation that the richer counterfactual elicitation would raise non-response, the direct method-preference item (PUC) draws *more* “don’t know” than the hypothetical switch item (CCU).

**Table A27:** Analytic-*N* attrition from item missingness: PUC vs. CCU.

|  | Assigned |  |  |  |
|  | Assigned | Scored | Lost | LostPct |
|---|---|---|---|---|
| PUC (Arm 2) | 334 | 264 | 70 | 21.0 |
| CCU (Arm 4) | 335 | 299 | 36 | 10.7 |

*Note:* Scored = non-missing on the final indicator. The richer counterfactual measure (CCU) loses fewer respondents to item missingness than the direct measure (PUC).

**Table A28:** Randomization by baseline contraceptive use at screening.

|  | Reached screening item | Randomized | % randomized |
|---|---|---|---|
| Not using / don’t know | 628 | 305 | 48.6 |
| Using / sometimes | 1262 | 1262 | 100.0 |

*Note:* Baseline use is measured at the screening item that routes respondents to randomization.

**Table A29:** Realized arm allocation by baseline use stratum.

|  | Baseline users (N) | Share / p | Baseline non-users (N) | Share / p |
|---|---|---|---|---|
| PFM | 315 | 24.960 | 56 | 18.361 |
| PUC | 272 | 21.553 | 61 | 20.000 |
| CCC | 257 | 20.365 | 53 | 17.377 |
| CCU | 265 | 20.998 | 69 | 22.623 |
| ITU | 153 | 12.124 | 66 | 21.639 |
| Goodness of fit: equal shares (p) | . | 0.000 | . | 0.572 |
| Goodness of fit: 3:3:3:3:2 (p) | . | 0.016 | . | 0.003 |

*Note:* Shares are percentages of the stratum’s randomized respondents. Bottom rows are chi-square goodness-of-fit p-values (4 df).

**Table A30:** In-module current use vs. baseline use at screening, by arm.

|  | Baseline users reporting non-use (%) | Baseline non-users reporting use (%) | In-module use (%) | Baseline use (%) | Cohen's *κ* |
|---|---|---|---|---|---|
| PFM | 20.0 | 10.9 | 69.6 | 84.9 | 0.49 |
| PUC | 11.6 | 22.8 | 76.9 | 82.4 | 0.58 |
| CCC | 10.0 | 15.7 | 77.5 | 83.1 | 0.66 |
| CCU | 11.5 | 19.1 | 74.1 | 79.3 | 0.63 |

*Note:* Joint test that arm shifts in-module use, controlling for baseline use (LPM, robust SE): p = 0.002.

**Table B31:** Appendix: Means and standard deviations by arm, including ITU.

|  | PFM |  | PUC |  | CCC |  | CCU |  | ITU |  |
|---|---|---|---|---|---|---|---|---|---|---|
| Aligned (=1) | 0.550 | (0.498) | 0.750 | (0.434) | 0.353 | (0.479) | 0.726 | (0.447) | 0.234 | (0.425) |
| Concordance, control (1 - discordance) (=1) | 0.724 | (0.448) | 0.746 | (0.436) | 0.747 | (0.435) | 0.707 | (0.456) | 0.706 | (0.457) |
| Unmet Need (=1) | 0.162 | (0.369) | 0.148 | (0.355) | 0.137 | (0.345) | 0.166 | (0.373) | 0.218 | (0.414) |
| Unwanted FP (=1) | 0.114 | (0.318) | 0.107 | (0.309) | 0.116 | (0.320) | 0.127 | (0.334) | 0.076 | (0.266) |
| Current use of FP (=1) | 0.696 | (0.461) | 0.769 | (0.422) | 0.775 | (0.418) | 0.741 | (0.439) | 0.637 | (0.482) |
| Wants none / no more | 0.345 | (0.476) | 0.360 | (0.481) | 0.405 | (0.492) | 0.326 | (0.469) | 0.402 | (0.492) |
| Wants to space 2+ / limit | 0.552 | (0.498) | 0.550 | (0.498) | 0.602 | (0.490) | 0.607 | (0.489) | 0.613 | (0.488) |
| Wants to wait 2+ years | 0.206 | (0.405) | 0.190 | (0.393) | 0.197 | (0.399) | 0.281 | (0.450) | 0.211 | (0.409) |
| Observations | 371 |  | 334 |  | 309 |  | 334 |  | 219 |  |

*Note:* Standard deviations in parentheses. ITU (Arm 5) captures future intention and is reported separately from the four method-specific indicators.

**Table B32:** Appendix: Logit and AME estimates including ITU (PFM = reference)

|  | Unadj. logit | Adj. logit | Adj. AME |
|---|---|---|---|
| main |  |  |  |
| PUC vs PFM | 0.896<sup>***</sup> | 0.942<sup>***</sup> | 0.209<sup>***</sup> |
|  | (0.181) | (0.183) | (0.039) |
| CCC vs PFM | -0.811<sup>***</sup> | -0.787<sup>***</sup> | -0.191<sup>***</sup> |
|  | (0.168) | (0.168) | (0.040) |
| CCU vs PFM | 0.771<sup>***</sup> | 0.804<sup>***</sup> | 0.182<sup>***</sup> |
|  | (0.171) | (0.172) | (0.038) |
| ITU vs PFM | -1.391<sup>***</sup> | -1.375<sup>***</sup> | -0.311<sup>***</sup> |
|  | (0.231) | (0.236) | (0.046) |
| Kenya (vs India) |  | 0.009 |  |
|  |  | (0.199) |  |
| English language |  | 0.212 |  |
|  |  | (0.209) |  |
| Age (years) |  | -0.021<sup>*</sup> |  |
|  |  | (0.013) |  |
| University or Vocational / Adult Education |  | -0.060 |  |
|  |  | (0.133) |  |
| Married |  | 0.028 |  |
|  |  | (0.151) |  |
| Has 1+ children |  | 0.238 |  |
|  |  | (0.171) |  |
| Constant | 0.203<sup>*</sup> | 0.420 |  |
|  | (0.111) | (0.367) |  |
| Joint test of arm equality: χ<sup>2</sup> | 164.01 | 163.84 | 227.00 |
| degrees of freedom | 4 | 4 | 4 |
| p-value | 0.000 | 0.000 | 0.000 |
| Observations | 1305 | 1297 | 1297 |

*Note:* Robust standard errors in parentheses. Columns 1-2 report logit coefficients; Column 3 reports adjusted average marginal effects (proportions). <sup>\*</sup> *p* < 0.10, <sup>\*\*</sup> *p* < 0.05, <sup>\*\*\*</sup> *p* < 0.01

**Table B33:** Appendix: Pairwise differences in alignment probability, including ITU.

|  | Diff. |  |  |  |
|  | Diff | p_unadj | p_bonf | p_sidak |
|---|---|---|---|---|
| PUC vs PFM | 0.209 | 0.000 | 0.000 | 0.000 |
| CCC vs PFM | -0.191 | 0.000 | 0.000 | 0.000 |
| CCU vs PFM | 0.182 | 0.000 | 0.000 | 0.000 |
| ITU vs PFM | -0.311 | 0.000 | 0.000 | 0.000 |
| CCC vs PUC | -0.400 | 0.000 | 0.000 | 0.000 |
| CCU vs PUC | -0.026 | 0.479 | 1.000 | 0.999 |
| ITU vs PUC | -0.520 | 0.000 | 0.000 | 0.000 |
| CCU vs CCC | 0.374 | 0.000 | 0.000 | 0.000 |
| ITU vs CCC | -0.120 | 0.011 | 0.106 | 0.101 |
| ITU vs CCU | -0.493 | 0.000 | 0.000 | 0.000 |

*Note:* Each row is the row arm minus the column arm. Linear probability model adjusting for country, language, age, education, marital status, and parity. p-values: unadjusted, Bonferroni-adjusted, and Sidak-adjusted across the 10 pairwise contrasts.

**Table B34:**
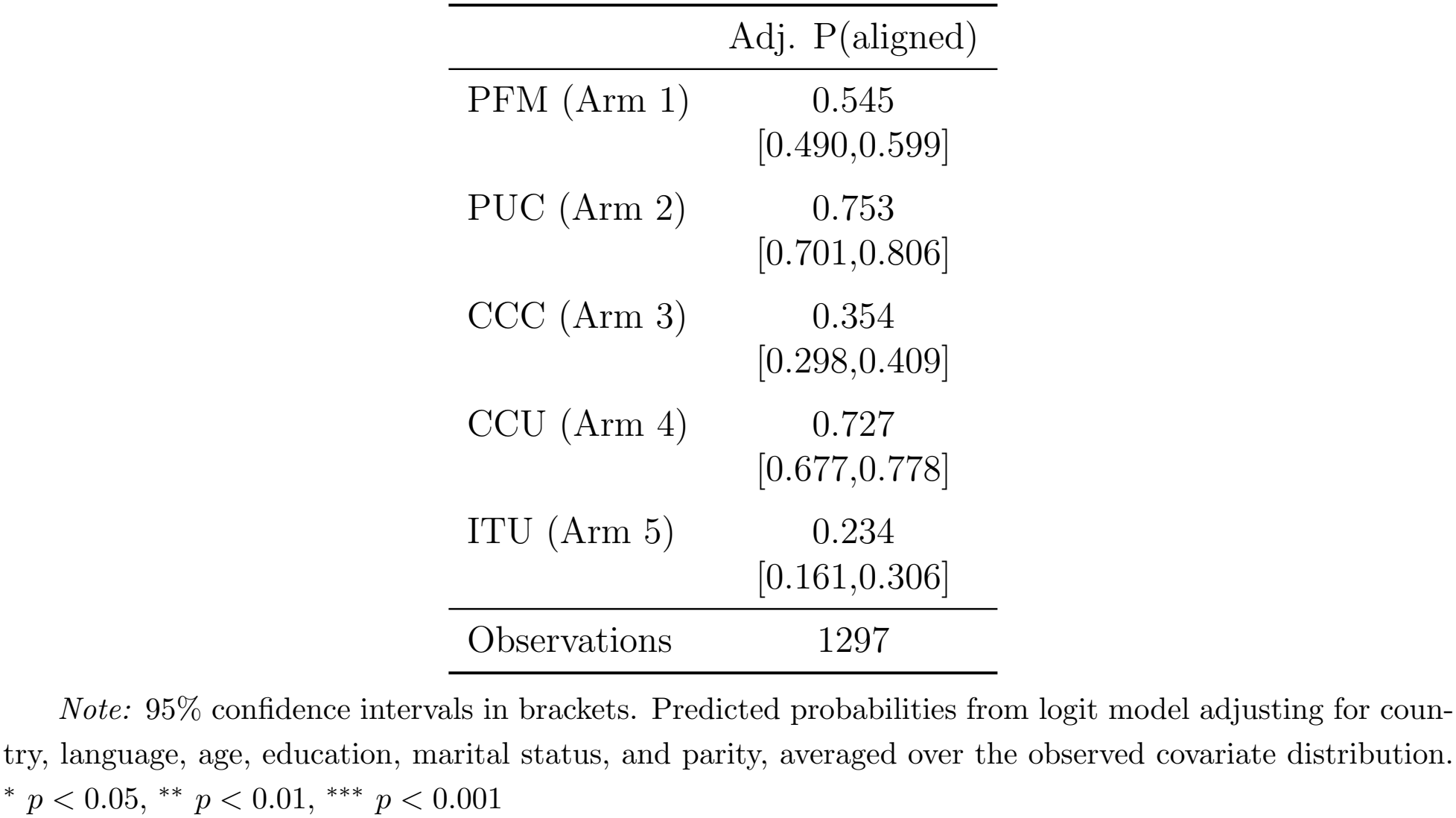
Appendix: Adjusted probability of alignment by indicator, including ITU.

|  | Adj. P(aligned) |
|---|---|
| PFM (Arm 1) | 0.545 |
|  | [0.490,0.599] |
| PUC (Arm 2) | 0.753 |
|  | [0.701,0.806] |
| CCC (Arm 3) | 0.354 |
|  | [0.298,0.409] |
| CCU (Arm 4) | 0.727 |
|  | [0.677,0.778] |
| ITU (Arm 5) | 0.234 |
|  | [0.161,0.306] |
| Observations | 1297 |

*Note:* 95% confidence intervals in brackets. Predicted probabilities from logit model adjusting for country, language, age, education, marital status, and parity, averaged over the observed covariate distribution. <sup>\*</sup> *p* < 0.05, <sup>\*\*</sup> *p* < 0.01, <sup>\*\*\*</sup> *p* < 0.001

**Table B35:** Appendix: ITU alignment vs control concordance and unmet need (Arm 5)

|  | P(aligned) |  |  |  |
|  | p_align | p_compare | kappa | mcnemar_p |
|---|---|---|---|---|
| ITU vs control concordance | 0.234 | 0.706 | -0.021 | 0.000 |
| ITU vs unmet-need concordance | 0.234 | 0.782 | 0.001 | 0.000 |

*Note:* Both measures are observed on the same Arm 5 respondents. Cohen's κ measures agreement between the two binary classifications.

**Table B36:** Appendix: Distribution of ITU (Arm 5) respondents by alignment category (percentages)

|  | ITU |
|  | ITU |
|---|---|
| Aligned: wanted user (satisfied) | 8.8 |
| Aligned: wanted non-user | 14.6 |
| Misaligned: unmet need | 33.6 |
| Misaligned: unwanted use | 33.6 |
| Misaligned: switcher | 9.5 |
| Observations (N) | 137.0 |

*Note:* Column reports the percentage of Arm 5 respondents in each category. Denominator in the bottom row.

## B Intention to Use: The Fifth Indicator

The main analysis compares the four indicators that classify women by their *current* method preference. A fifth arm fielded a modified measure of intention to use contraception (ITU). Unlike the conventional ITU indicator, which is defined only among non-users, our measure classifies both users and non-users, so that an ITU-based alignment outcome can be placed on the same footing as the other four arms and can also be entered into the same regression framework. We report ITU separately here, rather than alongside PFM, PUC, CCC, and CCU, because it is anchored on a woman’s *future* intention to use rather than on whether her current behavior matches her current preference. This makes ITU a conceptually distinct construct: it asks whether a woman intends to use contraception going forward, not whether she is presently in a state of preference-behavior alignment. The results below should therefore be read as a supplementary comparison rather than as a fifth entry in the main ranking of indicators.

Table B.1 reports unadjusted means by arm with ITU included. ITU produces the lowest unadjusted alignment of any arm, at 23.4 percent, well below even CCC (35.3 percent). ITU’s low alignment is a property of the indicator: because it is anchored on future intention, it classifies as misaligned a larger share of women whose present behavior the other indicators would treat as concordant. The ITU arm also shows the lowest current use (63.7 percent) and the highest unmet need (21.8 percent) of the five arms, but these are not products of the ITU classification; rather, current use comes from the ITU module’s own use question, and unmet need combines it with common-block fertility preferences. Their arm-level differences are therefore better read as chance imbalance, complete-case denominator differences, or differences in how the use question performs across modules (Table A30) than as consequences of ITU’s future-oriented logic.

Table B.2 reports the logit and average marginal effect (AME) estimates with ITU added as a fifth arm and PFM as the reference. The omnibus Wald test of arm equality is rejected at *p <* 0.001 (now on four degrees of freedom to reflect the five-arm design). ITU is the most discordant arm relative to PFM, where the adjusted AME is *−*31.1 p.p., roughly 1.6 times the magnitude of the CCC-PFM gap. Table B.4 expresses the same result as adjusted predicted probabilities averaged over the observed covariate distribution: ITU alignment is 23.4 percent (95% CI 16.1-30.6), the lowest of the five indicators and well separated from the direct elicitation measures. Table B.3 reports all ten pairwise contrasts. ITU’s contrasts with PFM, PUC, and CCU are large (31 to 52 p.p.) and remain significant at *p <* 0.001 under both corrections. Its contrast with CCC is smaller (12.0 p.p.; unadjusted *p* = 0.011) and does not survive either correction (Bonferroni *p* = 0.106; Sidak *p* = 0.101). It is therefore one of two contrasts that do not reach significance under adjustment, alongside CCU vs PUC, as in the four-arm analysis.

Table B.5 assesses how ITU agrees with the two traditional benchmarks within the Arm 5 sample. Agreement is effectively absent: Cohen’s *κ* is *−*0.021 against control concordance and 0.001 against the complement of unmet need, both around zero, and the McNemar test rejects equality of marginal prevalence at *p <* 0.001 in each case. ITU thus captures information that is not merely distinct from the traditional measures but essentially uncorrelated with them at the individual level.

Finally, Table B.6 decomposes the ITU arm into the five alignment categories. ITU distributes its misaligned women differently from the contraceptive-concordance indicators: 33.6 percent are classified as unmet need and the same as unwanted use, while only 9.5 percent are identified as switchers (aligned categories account for the remaining 23.4 percent: 8.8 percent satisfied users and 14.6 percent wanted non-users). Where CCU’s unconditioned design loads misalignment onto the switcher category, ITU’s future-intention framing instead loads it onto the extensive-margin categories of unmet need and unwanted use, reflecting that the question turns on whether a woman intends to use at all rather than on whether her current method is the one she would choose.

Taken together, these results situate ITU relative to the main findings without displacing them. When the use-level indicators are re-constructed on the method-specific footing used in the main analysis (Table A13), the hypothetical elicitation measures converge near 20 percent; ITU’s adjusted alignment of 23.4 percent sits just above that band. This proximity is consistent with the elicitation-effect interpretation developed in the main text—hypothetical and future-oriented framings surface more reported discordance than direct questions about the current method—but it should not be read as evidence that ITU measures the same construct. As discussed in section 5, ITU’s future orientation introduces an ambiguity that the present-focused indicators avoid, since an intention stated at no immediate behavioral cost need not reflect a woman’s current preference. We therefore retain ITU as an informative point of comparison while basing the study’s substantive conclusions on the four current-preference indicators.

## C Survey Instrument

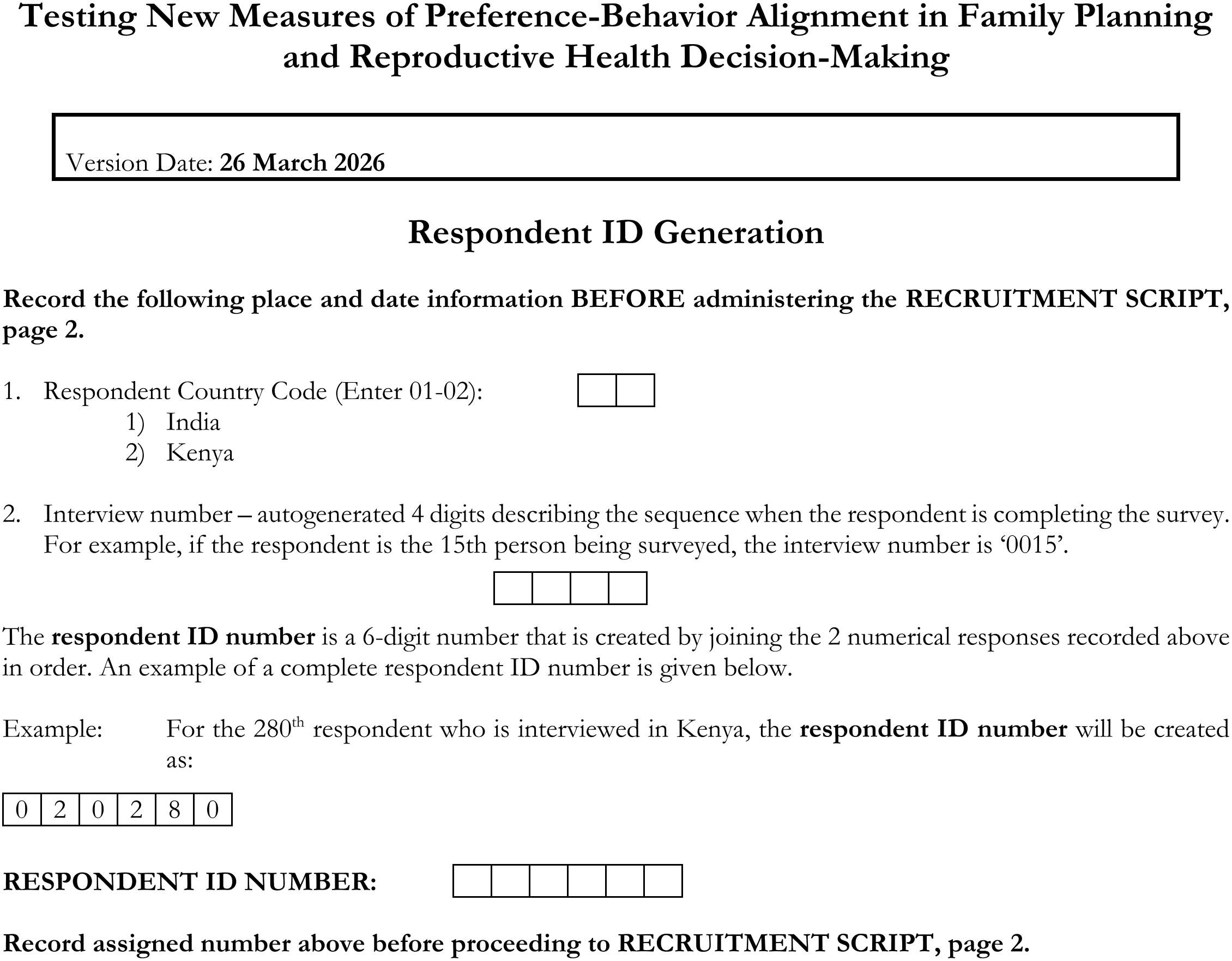

## Recruitment Script

### INTRODUCTION [ON WHATSAPP PLATFORM]

Nivi is conducting a survey and is asking questions about your family planning and reproductive health. You may participate if:

1. You are a woman between the ages of 18-49.
2. You are not currently pregnant.

This survey takes only about 5 minutes, and the information provided will be used to better understand this important issue. You will not be asked for your name, address, or other personal information that can identify you. The survey will not include your IP address. You don’t have to answer any question you don’t want to, and you can end the survey at any time. Any information you provide will be confidential.

### DETERMINING PARTICIPATION

| **No.** | **Question** | **Response** | **Skip Rules** |
|---|---|---|---|
| 1 | Are you willing to participate in this survey? | YES NO<br>NOT NOW | IF NO, GO TO **END**<br>IF YES, GO TO **THANKS** |
| **END** | Thank you for your time. Have a good day. |  | **END VISIT.** |

### THANKS

Thank you for agreeing to participate. You will now begin the survey.

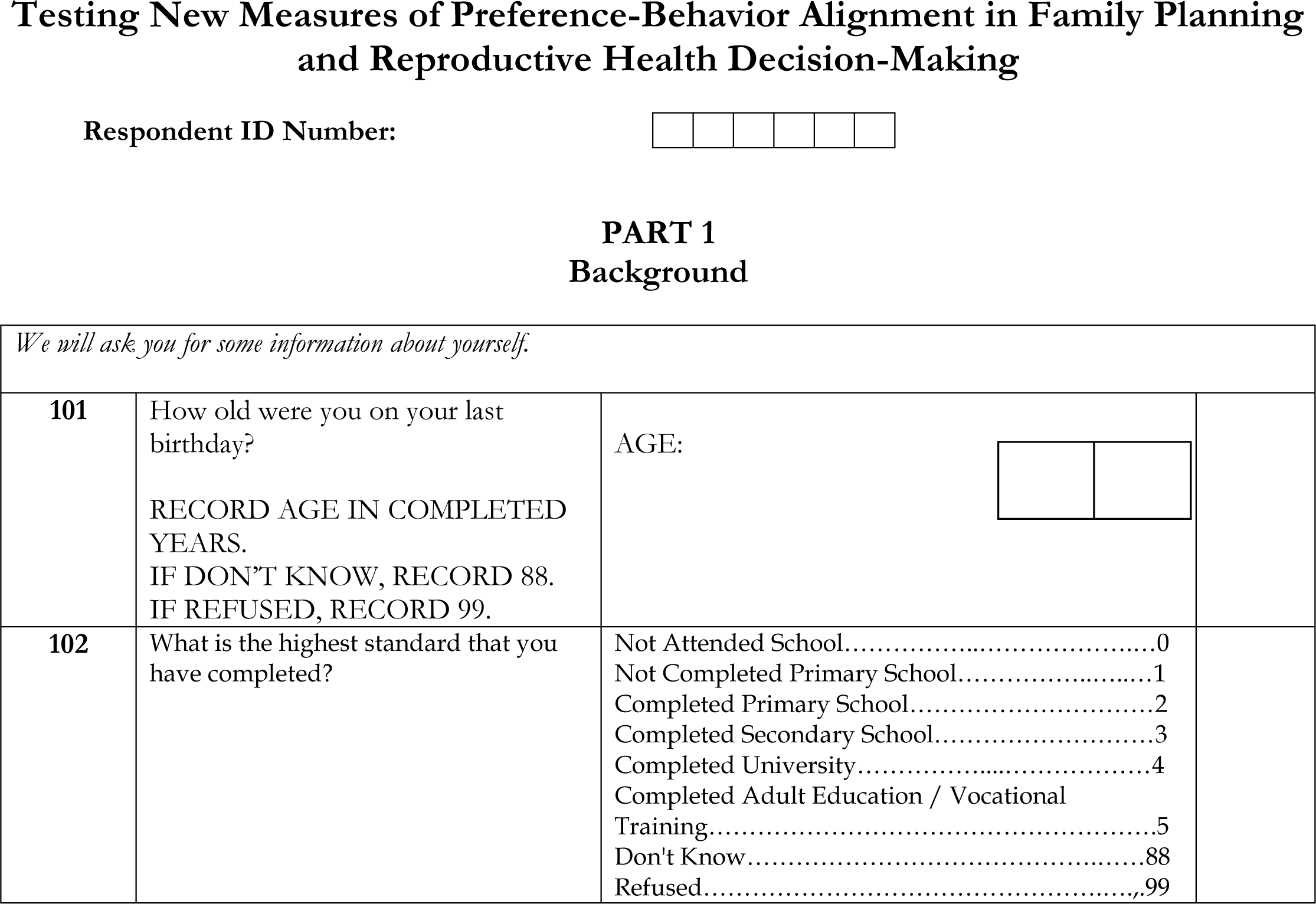

### PART 2

#### Reproduction

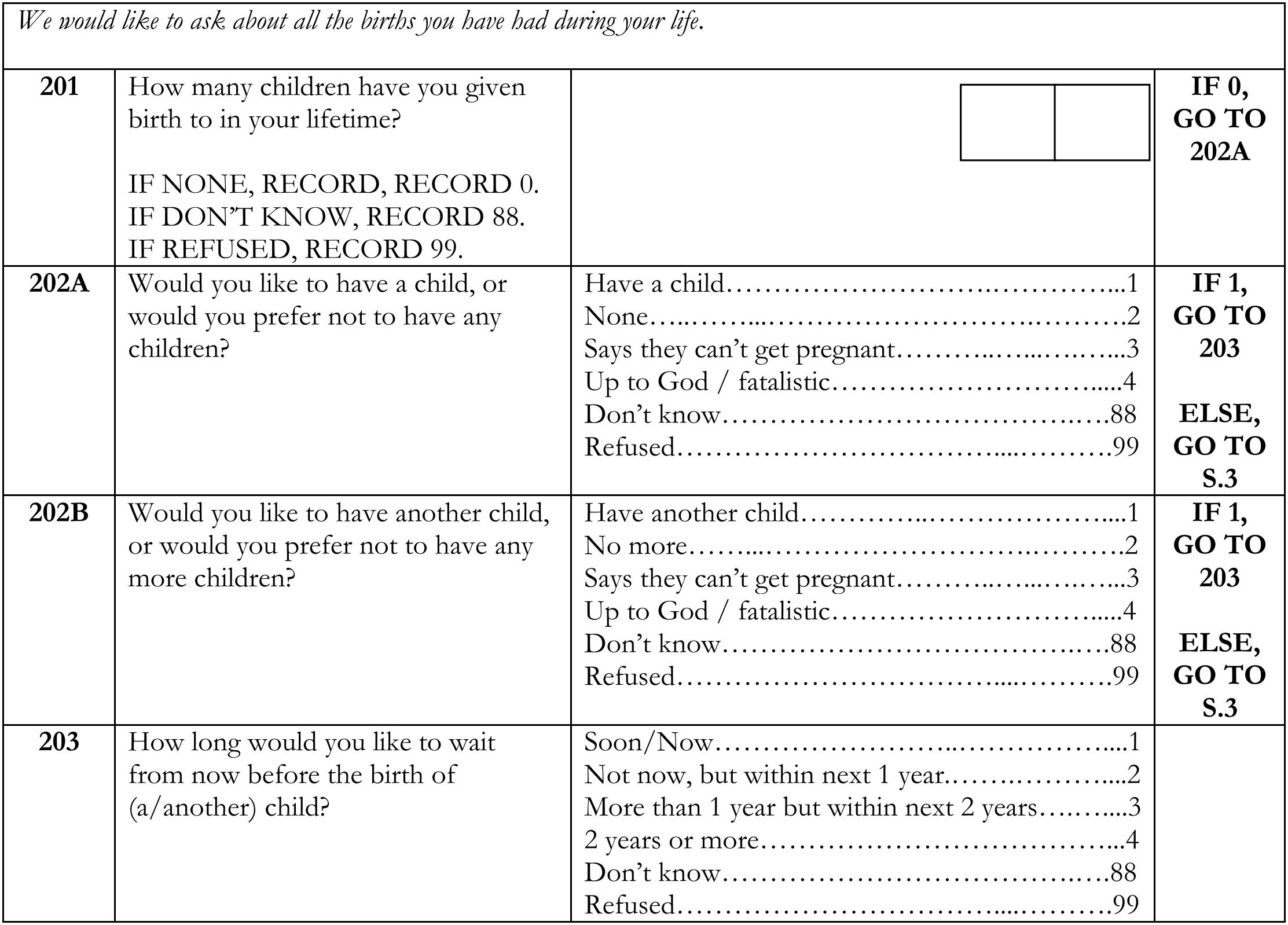

| *We would like to ask about all the births you have had during your life.* |  |  |  |
|---|---|---|---|
| **201** | How many children have you given birth to in your lifetime?<br>IF NONE, RECORD, RECORD 0.<br>IF DON’T KNOW, RECORD 88.<br>IF REFUSED, RECORD 99. |  | **IF 0, GO TO 202A** |
| **202A** | Would you like to have a child, or would you prefer not to have any children? | Have a child…………………………….……………...1<br>None…..……...…………………………….………….2<br>Says they can’t get pregnant…………..…...….…...3<br>Up to God / fatalistic…………………………….....4<br>Don’t know……………………………………….….88<br>Refused…………………………………....………….99 | **IF 1, GO TO 203<br>ELSE, GO TO S.3** |
| **202B** | Would you like to have another child, or would you prefer not to have any more children? | Have another child……………..…………………....1<br>No more……...…………………………….………….2<br>Says they can’t get pregnant…………..…...….…...3<br>Up to God / fatalistic…………………………….....4<br>Don’t know……………………………………….….88<br>Refused…………………………………....………….99 | **IF 1, GO TO 203<br>ELSE, GO TO S.3** |
| **203** | How long would you like to wait from now before the birth of (a/another) child? | Soon/Now…………………………..………………....1<br>Not now, but within next 1 year.…….…………....2<br>More than 1 year but within next 2 years….…....3<br>2 years or more………………………………………...4<br>Don’t know……………………………………….….88<br>Refused…………………………………....………….99 |  |

### PART 3

#### Contraception

**[RANDOMIZE PARTICIPANT INTO ARM A, ARM B, ARM C, ARM D, OR ARM E]**

**ARM A: Preference Aligned Fertility Management – ORIGINAL**

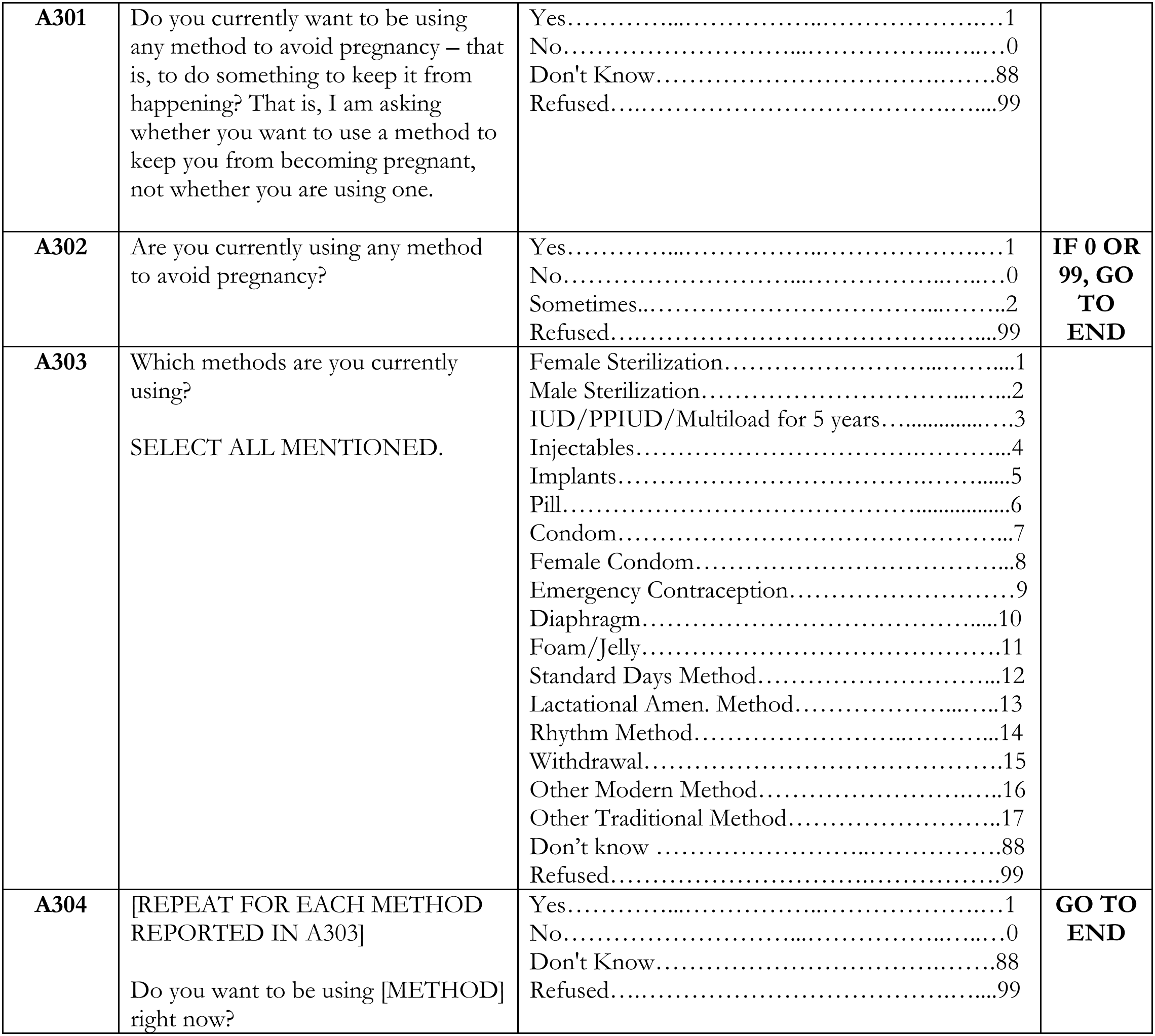

|  |  |  |  |
|---|---|---|---|
| **A301** | Do you currently want to be using any method to avoid pregnancy – that is, to do something to keep it from happening? That is, I am asking whether you want to use a method to keep you from becoming pregnant, not whether you are using one. | Yes…………...……………..……………….…1<br>No………………………...……………..…..…0<br>Don't Know…………………………….…….88<br>Refused….……………………………….…....99 |  |
| **A302** | Are you currently using any method to avoid pregnancy? | Yes…………...……………..……………….…1<br>No………………………...……………..…..…0<br>Sometimes..……………………………...……..2<br>Refused….……………………………….…....99 | **IF 0 OR 99, GO TO END** |
| **A303** | Which methods are you currently using?<br>SELECT ALL MENTIONED. | Female Sterilization……………………...……....1<br>Male Sterilization…………………………...…...2<br>IUD/PPIUD/Multiload for 5 years….............….3<br>Injectables…………………………….………...4<br>Implants……………………………….……......5<br>Pill……………………………………................6<br>Condom………………………………………...7<br>Female Condom………………………………...8<br>Emergency Contraception………………………9<br>Diaphragm………………………………….....10<br>Foam/Jelly…………………………………….11<br>Standard Days Method………………………...12<br>Lactational Amen. Method………………...…..13<br>Rhythm Method……………………..………...14<br>Withdrawal…………………………………….15<br>Other Modern Method…………………….…..16<br>Other Traditional Method……………………..17<br>Don’t know ……………………..…………….88<br>Refused………………………….…………….99 |  |
| **A304** | [REPEAT FOR EACH METHOD REPORTED IN A303]<br>Do you want to be using [METHOD] right now? | Yes…………...……………..……………….…1<br>No………………………...……………..…..…0<br>Don't Know…………………………….…….88<br>Refused….……………………………….…....99 | **GO TO END** |

**ARM B: Preference-Use Concordance for Contraception**

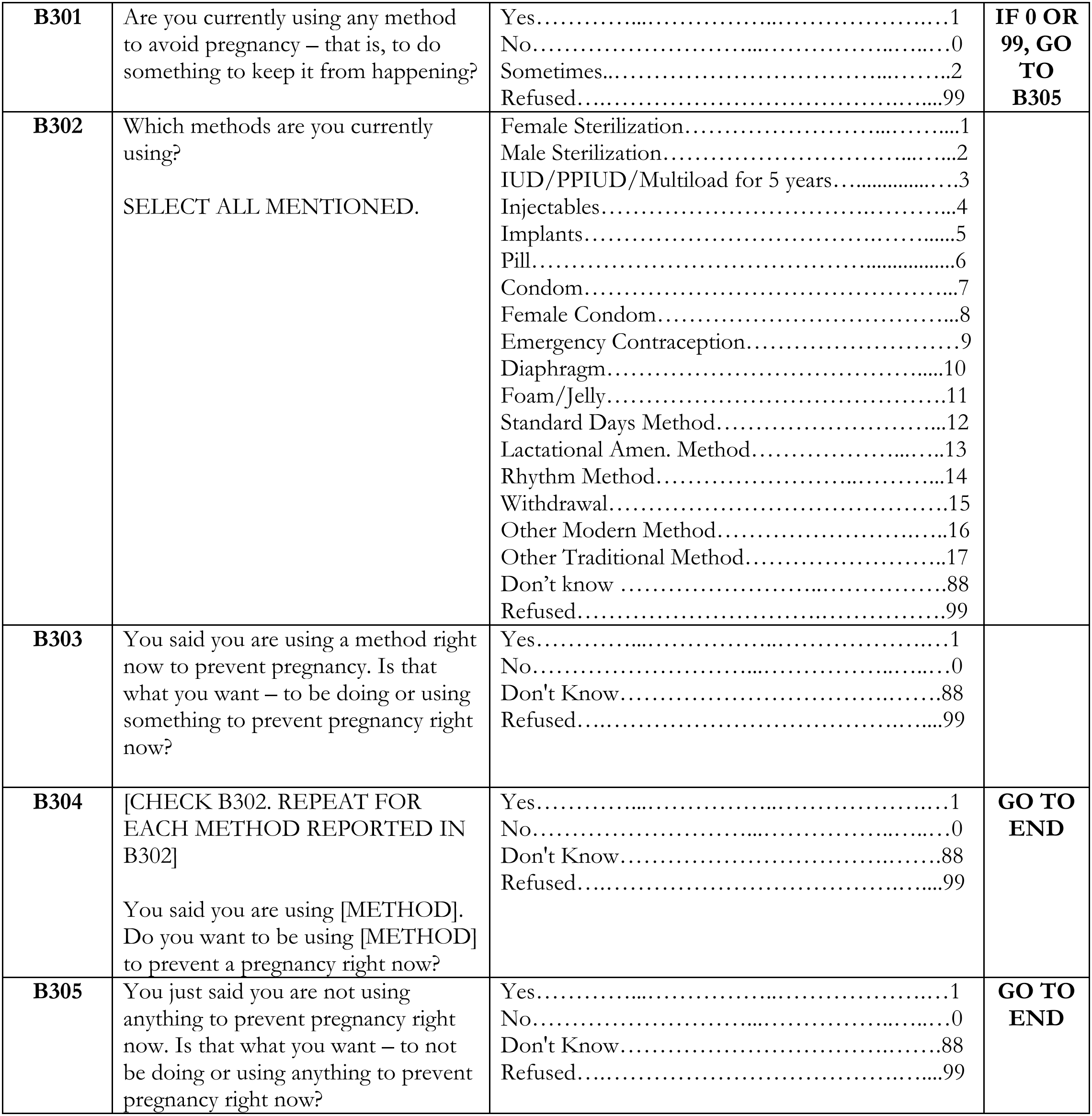

|  |  |  |  |
|---|---|---|---|
| **B301** | Are you currently using any method to avoid pregnancy – that is, to do something to keep it from happening? | Yes…………...……………..……………….…1<br>No………………………...……………..…..…0<br>Sometimes..……………………………...……..2<br>Refused….……………………………….…....99 | **IF 0 OR 99, GO TO B305** |
| **B302** | Which methods are you currently using?<br>SELECT ALL MENTIONED. | Female Sterilization……………………...……....1<br>Male Sterilization…………………………...…...2<br>IUD/PPIUD/Multiload for 5 years…..............….3<br>Injectables…………………………….………...4<br>Implants……………………………….……......5<br>Pill…………………………………….................6<br>Condom………………………………………...7<br>Female Condom………………………………...8<br>Emergency Contraception………………………9<br>Diaphragm………………………………….....10<br>Foam/Jelly…………………………………….11<br>Standard Days Method………………………...12<br>Lactational Amen. Method………………...…..13<br>Rhythm Method……………………..………...14<br>Withdrawal…………………………………….15<br>Other Modern Method…………………….…..16<br>Other Traditional Method……………………..17<br>Don’t know ……………………..…………….88<br>Refused………………………….…………….99 |  |
| **B303** | You said you are using a method right now to prevent pregnancy. Is that what you want – to be doing or using something to prevent pregnancy right now? | Yes…………...……………..……………….…1<br>No………………………...……………..…..…0<br>Don't Know…………………………….…….88<br>Refused….……………………………….…....99 |  |
| **B304** | [CHECK B302. REPEAT FOR EACH METHOD REPORTED IN B302]<br>You said you are using [METHOD]. Do you want to be using [METHOD] to prevent a pregnancy right now? | Yes…………...……………..……………….…1<br>No………………………...……………..…..…0<br>Don't Know…………………………….…….88<br>Refused….……………………………….…....99 | **GO TO END** |
| **B305** | You just said you are not using anything to prevent pregnancy right now. Is that what you want – to not be doing or using anything to prevent pregnancy right now? | Yes…………...……………..……………….…1<br>No………………………...……………..…..…0<br>Don't Know…………………………….…….88<br>Refused….……………………………….…....99 | **GO TO END** |

**ARM C: Contraceptive Concordance – CONDITIONED**

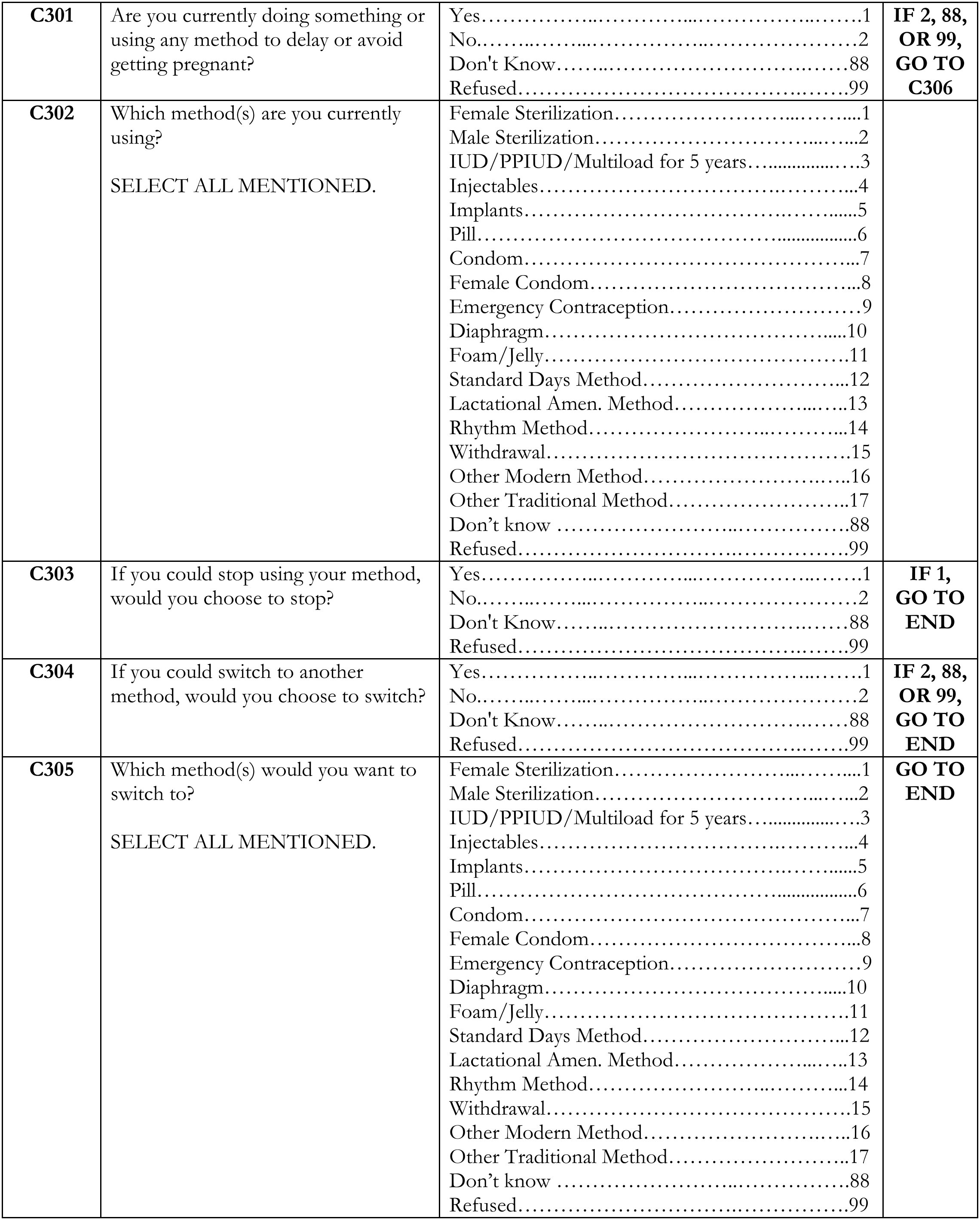
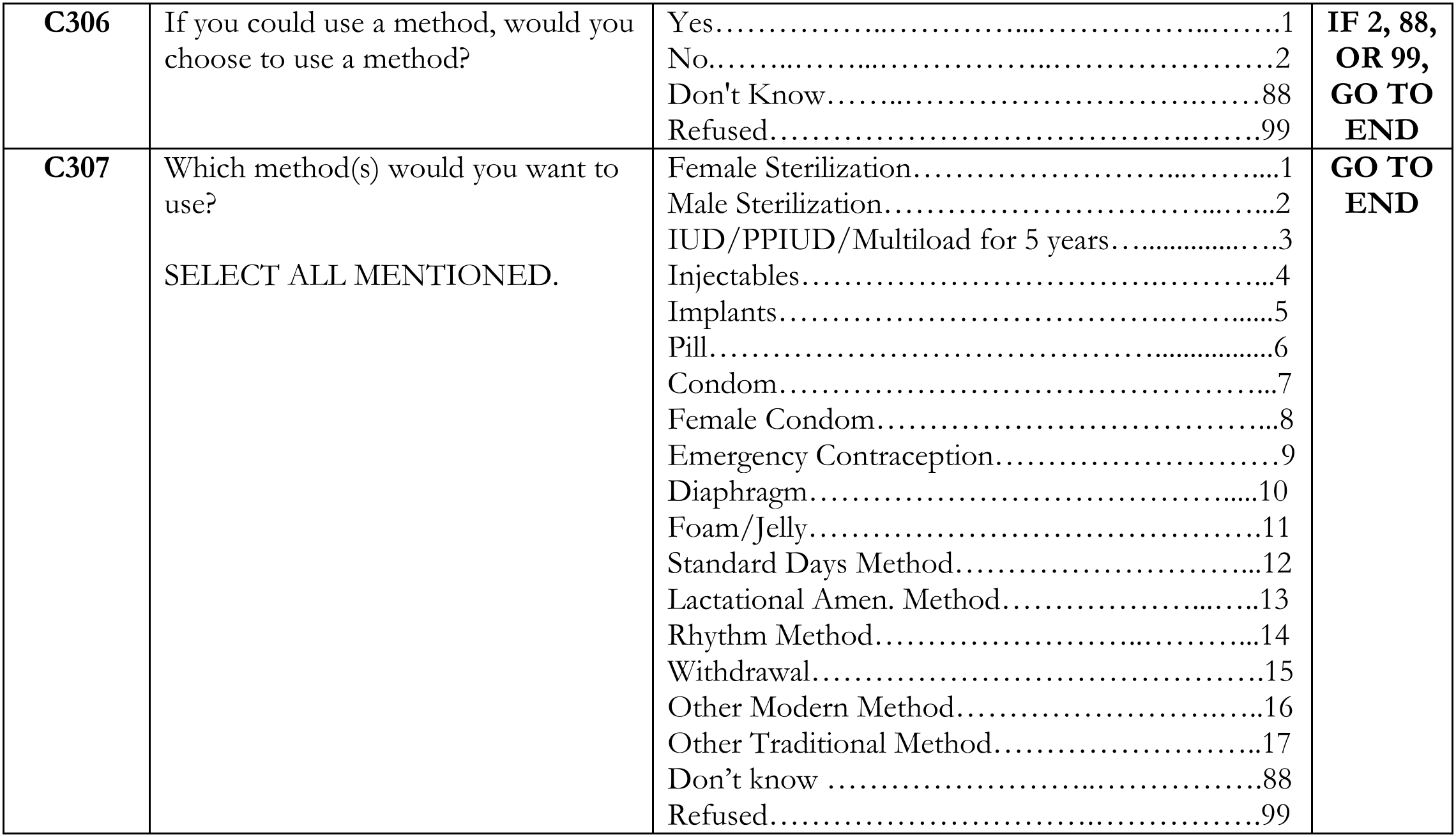

|  |  |  |  |
|---|---|---|---|
| **C301** | Are you currently doing something or using any method to delay or avoid getting pregnant? | Yes……………..…………...……………..…….1<br>No.……..……...……………..…………………2<br>Don't Know……..……………………….……88<br>Refused………………………………….…….99 | **IF 2, 88, OR 99, GO TO C306** |
| **C302** | Which method(s) are you currently using?<br>SELECT ALL MENTIONED. | Female Sterilization……………………...……....1<br>Male Sterilization…………………………...…...2<br>IUD/PPIUD/Multiload for 5 years…..............….3<br>Injectables…………………………….………...4<br>Implants……………………………….……......5<br>Pill…………………………………….................6<br>Condom………………………………………...7<br>Female Condom………………………………...8<br>Emergency Contraception………………………9<br>Diaphragm………………………………….....10<br>Foam/Jelly…………………………………….11<br>Standard Days Method………………………...12<br>Lactational Amen. Method………………...…..13<br>Rhythm Method……………………..………...14<br>Withdrawal…………………………………….15<br>Other Modern Method…………………….…..16<br>Other Traditional Method……………………..17<br>Don’t know ……………………..…………….88<br>Refused………………………….…………….99 |  |
| **C303** | If you could stop using your method, would you choose to stop? | Yes……………..…………...……………..…….1<br>No.……..……...……………..…………………2<br>Don't Know……..……………………….……88<br>Refused………………………………….…….99 | **IF 1, GO TO END** |
| **C304** | If you could switch to another method, would you choose to switch? | Yes……………..…………...……………..…….1<br>No.……..……...……………..…………………2<br>Don't Know……..……………………….……88<br>Refused………………………………….…….99 | **IF 2, 88, OR 99, GO TO END** |
| **C305** | Which method(s) would you want to switch to?<br>SELECT ALL MENTIONED. | Female Sterilization……………………...……....1<br>Male Sterilization…………………………...…...2<br>IUD/PPIUD/Multiload for 5 years…..............….3<br>Injectables…………………………….………...4<br>Implants……………………………….……......5<br>Pill…………………………………….................6<br>Condom………………………………………...7<br>Female Condom………………………………...8<br>Emergency Contraception………………………9<br>Diaphragm………………………………….....10<br>Foam/Jelly…………………………………….11<br>Standard Days Method………………………...12<br>Lactational Amen. Method………………...…..13<br>Rhythm Method……………………..………...14<br>Withdrawal…………………………………….15<br>Other Modern Method…………………….…..16<br>Other Traditional Method……………………..17<br>Don’t know ……………………..…………….88<br>Refused………………………….…………….99 | **GO TO END** |
| **C306** | If you could use a method, would you choose to use a method? | Yes……………..…………...……………..…….1<br>No.……..……...……………..…………………2<br>Don't Know……..……………………….……88<br>Refused………………………………….…….99 | **IF 2, 88, OR 99, GO TO END** |
| **C307** | Which method(s) would you want to use?<br>SELECT ALL MENTIONED. | Female Sterilization……………………...……....1<br>Male Sterilization…………………………...…...2<br>IUD/PPIUD/Multiload for 5 years…..............….3<br>Injectables…………………………….………...4<br>Implants……………………………….……......5<br>Pill…………………………………….................6<br>Condom………………………………………...7<br>Female Condom………………………………...8<br>Emergency Contraception………………………9<br>Diaphragm………………………………….....10<br>Foam/Jelly…………………………………….11<br>Standard Days Method………………………...12<br>Lactational Amen. Method………………...…..13<br>Rhythm Method……………………..………...14<br>Withdrawal…………………………………….15<br>Other Modern Method…………………….…..16<br>Other Traditional Method……………………..17<br>Don’t know ……………………..…………….88<br>Refused………………………….…………….99 | **GO TO END** |

**ARM D: Contraceptive Concordance – UNCONDITIONED**

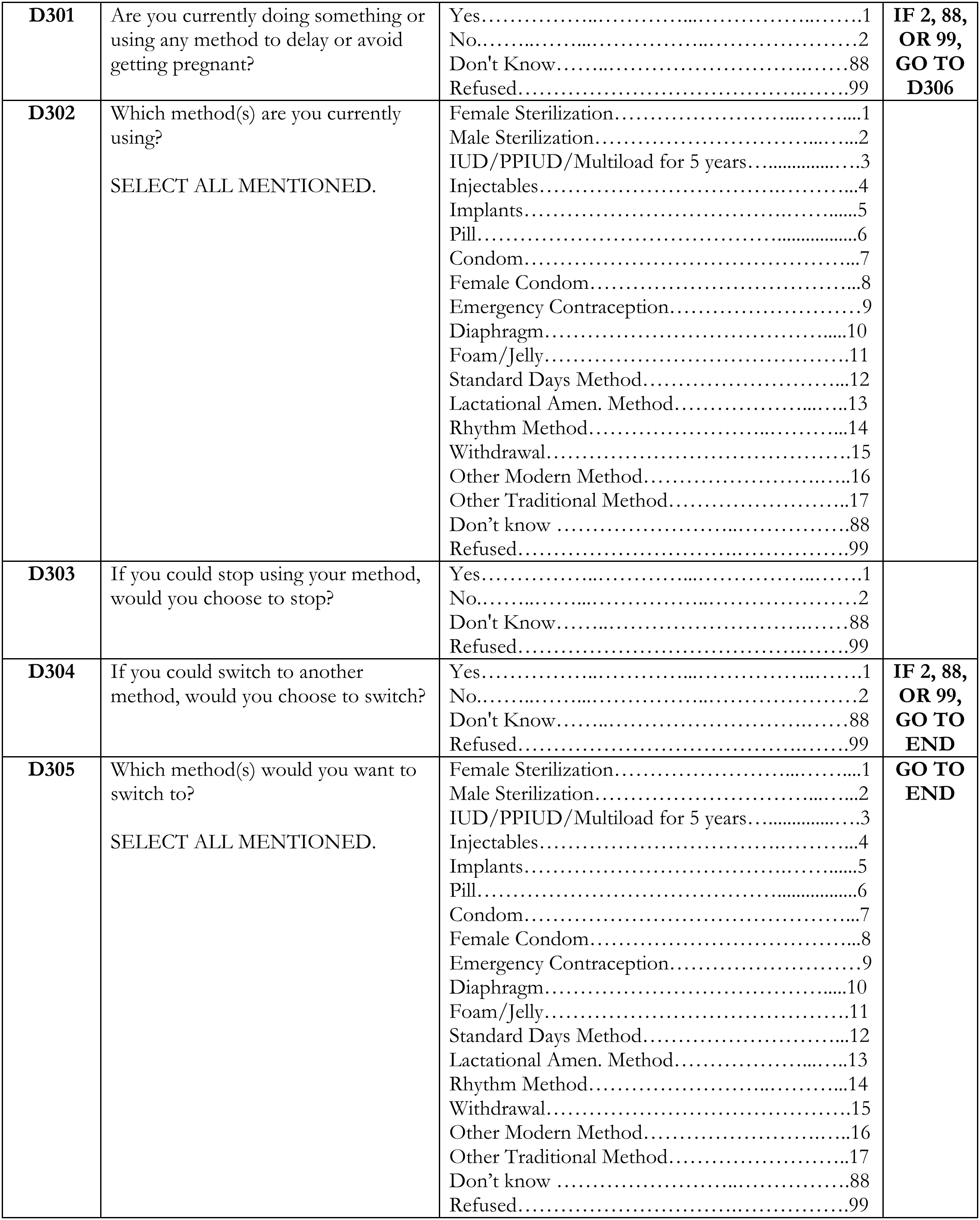
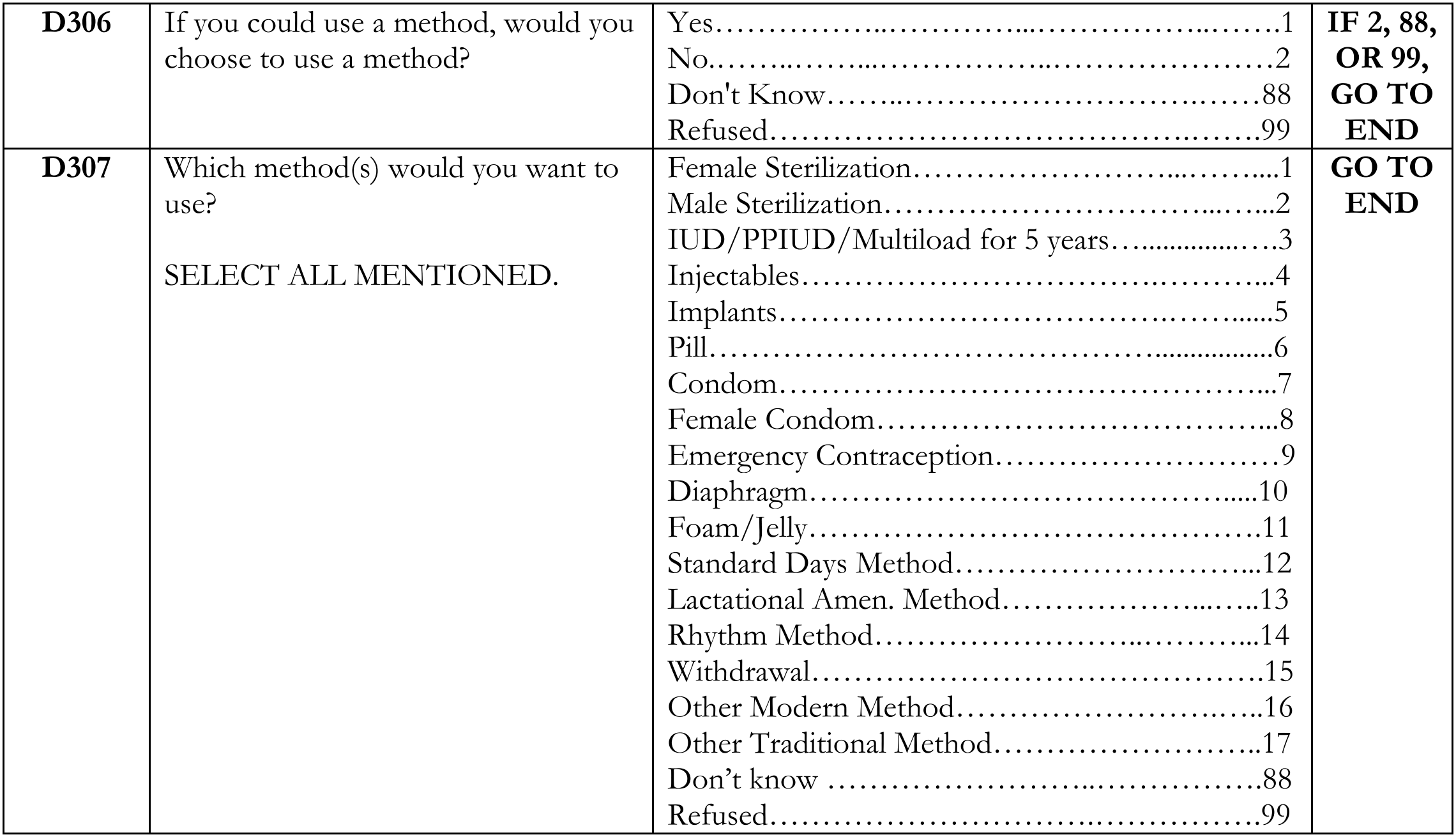

|  |  |  |  |
|---|---|---|---|
| **D301** | Are you currently doing something or using any method to delay or avoid getting pregnant? | Yes……………..…………...……………..…….1<br>No.……..……...……………..…………………2<br>Don't Know……..……………………….……88<br>Refused………………………………….…….99 | **IF 2, 88, OR 99, GO TO D306** |
| **D302** | Which method(s) are you currently using?<br>SELECT ALL MENTIONED. | Female Sterilization……………………...……....1<br>Male Sterilization…………………………...…...2<br>IUD/PPIUD/Multiload for 5 years….............….3<br>Injectables…………………………….………...4<br>Implants……………………………….……......5<br>Pill……………………………………................6<br>Condom………………………………………...7<br>Female Condom………………………………...8<br>Emergency Contraception………………………9<br>Diaphragm………………………………….....10<br>Foam/Jelly…………………………………….11<br>Standard Days Method………………………...12<br>Lactational Amen. Method………………...…..13<br>Rhythm Method……………………..………...14<br>Withdrawal…………………………………….15<br>Other Modern Method…………………….…..16<br>Other Traditional Method……………………..17<br>Don’t know ……………………..…………….88<br>Refused………………………….…………….99 |  |
| **D303** | If you could stop using your method, would you choose to stop? | Yes……………..…………...……………..…….1<br>No.……..……...……………..…………………2<br>Don't Know……..……………………….……88<br>Refused………………………………….…….99 |  |
| **D304** | If you could switch to another method, would you choose to switch? | Yes……………..…………...……………..…….1<br>No.……..……...……………..…………………2<br>Don't Know……..……………………….……88<br>Refused………………………………….…….99 | **IF 2, 88, OR 99, GO TO END** |
| **D305** | Which method(s) would you want to switch to?<br>SELECT ALL MENTIONED. | Female Sterilization……………………...……....1<br>Male Sterilization…………………………...…...2<br>IUD/PPIUD/Multiload for 5 years….............….3<br>Injectables…………………………….………...4<br>Implants……………………………….……......5<br>Pill……………………………………................6<br>Condom………………………………………...7<br>Female Condom………………………………...8<br>Emergency Contraception………………………9<br>Diaphragm………………………………….....10<br>Foam/Jelly…………………………………….11<br>Standard Days Method………………………...12<br>Lactational Amen. Method………………...…..13<br>Rhythm Method……………………..………...14<br>Withdrawal…………………………………….15<br>Other Modern Method…………………….…..16<br>Other Traditional Method……………………..17<br>Don’t know ……………………..…………….88<br>Refused………………………….…………….99 | **GO TO END** |
| **D306** | If you could use a method, would you choose to use a method? | Yes……………..…………...……………..…….1<br>No.……..……...……………..…………………2<br>Don't Know……..……………………….……88<br>Refused………………………………….…….99 | **IF 2, 88, OR 99, GO TO END** |
| **D307** | Which method(s) would you want to use?<br>SELECT ALL MENTIONED. | Female Sterilization……………………...……....1<br>Male Sterilization…………………………...…...2<br>IUD/PPIUD/Multiload for 5 years….............….3<br>Injectables…………………………….………...4<br>Implants……………………………….……......5<br>Pill……………………………………................6<br>Condom………………………………………...7<br>Female Condom………………………………...8<br>Emergency Contraception………………………9<br>Diaphragm………………………………….....10<br>Foam/Jelly…………………………………….11<br>Standard Days Method………………………...12<br>Lactational Amen. Method………………...…..13<br>Rhythm Method……………………..………...14<br>Withdrawal…………………………………….15<br>Other Modern Method…………………….…..16<br>Other Traditional Method……………………..17<br>Don’t know ……………………..…………….88<br>Refused………………………….…………….99 | **GO TO END** |

**ARM E: Intention to Use**

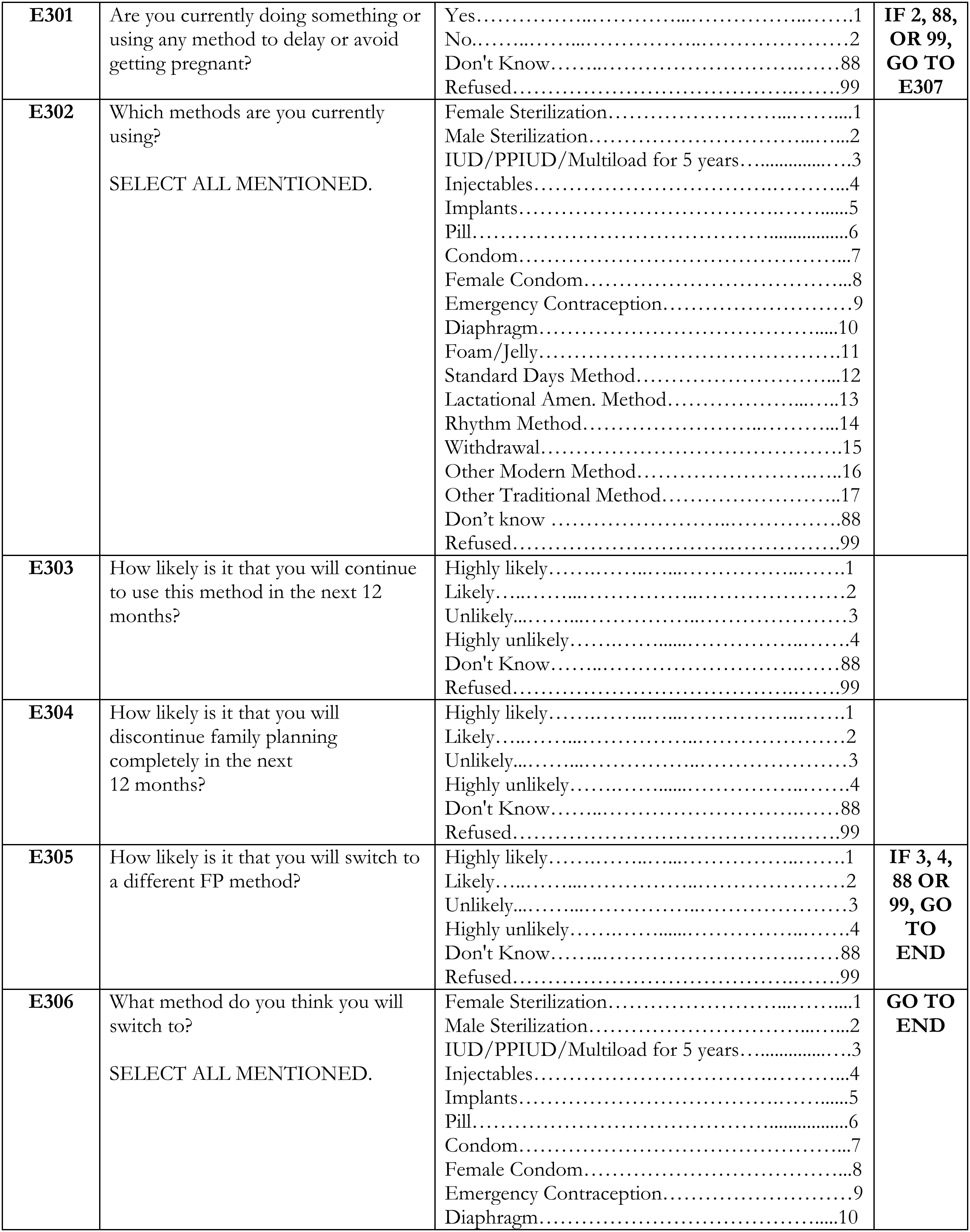
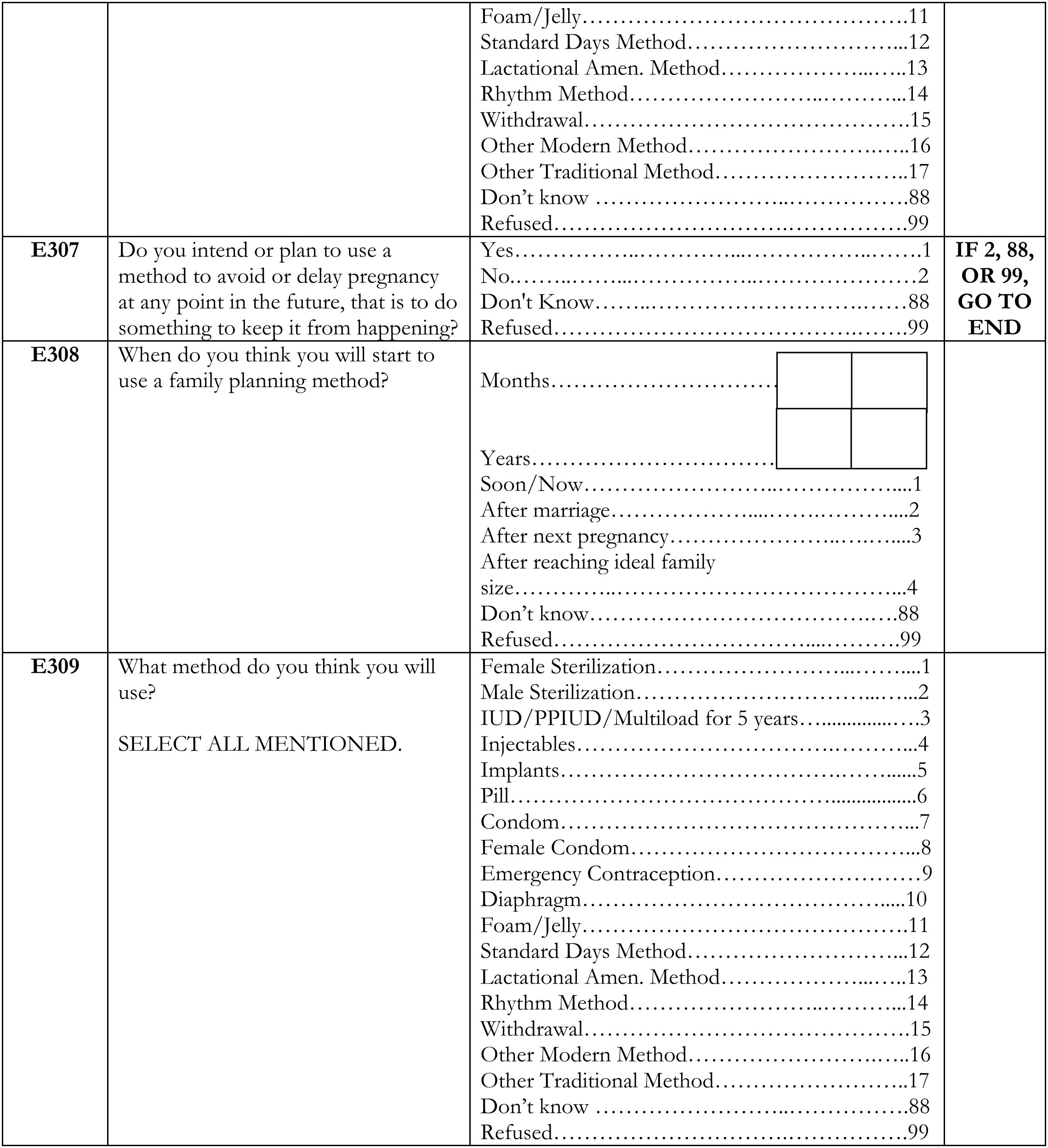

|  |  |  |  |
|---|---|---|---|
| **E301** | Are you currently doing something or using any method to delay or avoid getting pregnant? | Yes……………..…………...……………..…….1<br>No.……..……...……………..…………………2<br>Don't Know……..……………………….……88<br>Refused………………………………….…….99 | **IF 2, 88, OR 99, GO TO E307** |
| **E302** | Which methods are you currently using?<br>SELECT ALL MENTIONED. | Female Sterilization……………………...……....1<br>Male Sterilization…………………………...…...2<br>IUD/PPIUD/Multiload for 5 years…..............….3<br>Injectables…………………………….………...4<br>Implants……………………………….……......5<br>Pill…………………………………….................6<br>Condom………………………………………...7<br>Female Condom………………………………...8<br>Emergency Contraception………………………9<br>Diaphragm………………………………….....10<br>Foam/Jelly…………………………………….11<br>Standard Days Method………………………...12<br>Lactational Amen. Method………………...…..13<br>Rhythm Method……………………..………...14<br>Withdrawal…………………………………….15<br>Other Modern Method…………………….…..16<br>Other Traditional Method……………………..17<br>Don’t know ……………………..…………….88<br>Refused………………………….…………….99 |  |
| **E303** | How likely is it that you will continue to use this method in the next 12 months? | Highly likely…….……..…...……………..…….1<br>Likely…..……...……………..…………………2<br>Unlikely...……...……………..…………………3<br>Highly unlikely…….……......……………..…….4<br>Don't Know……..……………………….……88<br>Refused………………………………….…….99 |  |
| **E304** | How likely is it that you will discontinue family planning completely in the next<br>12 months? | Highly likely…….……..…...……………..…….1<br>Likely…..……...……………..…………………2<br>Unlikely...……...……………..…………………3<br>Highly unlikely…….……......……………..…….4<br>Don't Know……..……………………….……88<br>Refused………………………………….…….99 |  |
| **E305** | How likely is it that you will switch to a different FP method? | Highly likely…….……..…...……………..…….1<br>Likely…..……...……………..…………………2<br>Unlikely...……...……………..…………………3<br>Highly unlikely…….……......……………..…….4<br>Don't Know……..……………………….……88<br>Refused………………………………….…….99 | **IF 3, 4, 88 OR 99, GO TO END** |
| **E306** | What method do you think you will switch to?<br>SELECT ALL MENTIONED. | Female Sterilization……………………...……....1<br>Male Sterilization…………………………...…...2<br>IUD/PPIUD/Multiload for 5 years…..............….3<br>Injectables…………………………….………...4<br>Implants……………………………….……......5<br>Pill…………………………………….................6<br>Condom………………………………………...7<br>Female Condom………………………………...8<br>Emergency Contraception………………………9<br>Diaphragm………………………………….....10 | **GO TO END** |
|  |  | Foam/Jelly…………………………………….11<br>Standard Days Method………………………...12<br>Lactational Amen. Method………………...…..13<br>Rhythm Method……………………..………...14<br>Withdrawal…………………………………….15<br>Other Modern Method…………………….…..16<br>Other Traditional Method……………………..17<br>Don’t know ……………………..…………….88<br>Refused………………………….…………….99 |  |
| **E307** | Do you intend or plan to use a method to avoid or delay pregnancy at any point in the future, that is to do something to keep it from happening? | Yes……………..…………...……………..…….1<br>No.……..……...……………..…………………2<br>Don't Know……..……………………….……88<br>Refused………………………………….…….99 | **IF 2, 88, OR 99, GO TO END** |
| **E308** | When do you think you will start to use a family planning method? | Months…………………………<br>Years……………………………<br>Soon/Now……………………..……………....1<br>After marriage………………....…….………....2<br>After next pregnancy…………………..….…....3<br>After reaching ideal family size…………..………………………………...4<br>Don’t know……………………………….….88<br>Refused……………………………....……….99 |  |
| **E309** | What method do you think you will use?<br>SELECT ALL MENTIONED. | Female Sterilization……………………...……....1<br>Male Sterilization…………………………...…...2<br>IUD/PPIUD/Multiload for 5 years…..............….3<br>Injectables…………………………….………...4<br>Implants……………………………….……......5<br>Pill…………………………………….................6<br>Condom………………………………………...7<br>Female Condom………………………………...8<br>Emergency Contraception………………………9<br>Diaphragm………………………………….....10<br>Foam/Jelly…………………………………….11<br>Standard Days Method………………………...12<br>Lactational Amen. Method………………...…..13<br>Rhythm Method……………………..………...14<br>Withdrawal…………………………………….15<br>Other Modern Method…………………….…..16<br>Other Traditional Method……………………..17<br>Don’t know ……………………..…………….88<br>Refused………………………….…………….99 |  |

**END**

We have now reached the end of this survey. Thank you for your time and participation. Have a good day.

**SAVE AND END SURVEY**

## Footnotes

1 Age is taken from the respondent’s Nivi profile; the survey’s age question was used for eligibility screening.

2 Unlike the conventional ITU indicator, which is defined only among non-users, our measure classifies both users and non-users so that it is comparable to the other four arms.

3 Throughout, we use “switcher” as shorthand for a woman who is using a method but reports she does not want to be using her current method. The term denotes this preference state, not an observed act of switching: whether she would, or could, actually switch is not measured.

4 “Do you currently want to be using any method to avoid pregnancy?”

5 “Do you want to be using this method right now?”

6 “Is using a method what you want?”

7 “Is not using a method what you want?” - coded as wanting a method when the answer is “no”.

8 “Do you want to be using [METHOD] right now?”

9 “Would you use a method to avoid pregnancy?” (asked of non-users).

10 “Would you stop using your method?” (asked of users).

11 Unmet need and unwanted FP use for each respondent are calculated using the respective current use questions from each assigned arm.

12 This is a simplified operationalization of unmet need built from fertility timing preferences and current use; it does not incorporate the postpartum amenorrhea, fecundity, or pregnancy intention refinements of the full DHS algorithm (Bradley et al., 2012; Cleland et al., 2014). Women who report that childbearing is ‘up to God’, that they cannot get pregnant, or who do not know their preferred timing are coded as having no spacing or limiting demand.

13 For ITU, future intention items (“. . . at any time in the future”) were added to the hypothetical elicitation items.tions about *preference* or were instead answered as questions about current *behavior*, social *norms*, or future *plans*. Because the qualitative sample is small and not designed for statistical inference, we report comprehension patterns as counts of respondents rather than as population estimates and use illustrative verbatim responses (identified by participant number, location, and education) to characterize each pattern.

14 The analytic sample for the alignment-outcome regressions is smaller (N = 1,160) due to item-level missingness on the alignment-determining survey questions.

15 Because current use is drawn from each arm’s own randomized module rather than a common pre-randomization item, the cross-arm range may partly reflect differences in question wording, ordering, and priming across arms.

16 Current contraceptive use is measured within each arm rather than as a common baseline item and ranges from 69 to 78 percent across arms. Holding use reported at screening fixed, arm assignment shifts reported in-module use (*p* = 0.002; Table A30), so this comparison is an outcome of the module rather than a balance check.

17 McNemar tests reject equality of marginal prevalence against demand satisfied for every indicator (Table A12, with *p <* 0.001 for PFM, CCC and CCU and *p* = 0.003 for PUC). Against control concordance (Table A11), they reject for PFM and CCC but not for PUC (*p* = 1.000) or CCU (*p* = 0.275), where these two classify nearly the same share of women as aligned as the benchmark, but, as the low *κ* values show, not the same women. ITU’s agreement with both benchmarks is near zero (Appendix B).

18 Stratifying by country removes only the between-country component of the variation in current contraceptive use; because current use is mechanically tied to the alignment outcome, any within-country differences in current use across arms remain unadjusted, and the stratified estimates do not address that residual. Randomization within baseline use strata is the basis for treating those within-country differences as chance imbalance rather than a confounder.

19 Because switchers are isolated as their own subcategory rather than absorbed into the aligned categories, the misaligned totals reported here correspond to the method-specific definition of alignment (the modified CCC and CCU of Section 3.6), in which a switcher is counted as misaligned. They therefore differ from the original use-level CCC and CCU prevalences (35.3 and 72.6 percent aligned) in Table A19, under which switchers are counted as aligned.

